# Mega-analysis of cortical folding asymmetries associated with hallucinations in schizophrenia spectrum disorder via the ENIGMA consortium

**DOI:** 10.64898/2026.12.09.26370026

**Authors:** Shun-Chin Jim Wu, Yann Quidé, Héloïse de Vareilles, Stener Nerland, Ingrid Agartz, Freda Scheffler, Henk Temmingh, Kyle M. Jensen, Vince D. Calhoun, Andriana Karuk, Raymond Salvador, Edith Pomarol-Clotet, Bin Wan, Asia Ferrari, Matthias Kirschner, Stefan Kaiser, Melissa J. Green, Nooshin Javaheripour, Dominik Grotegerd, Frederike Stein, Tilo Kircher, Udo Dannlowski, Derin Cobia, Lei Wang, Amanda L. Rodrigue, David C. Glahn, Patricia Segura, Rafael Romero-Garcia, Benedicto Crespo-Facorro, Nerisa Banaj, Daniela Vecchio, Simone Elia, Federico Fiori Nastro, Mihai Avram, Stefan Borgwardt, Qian Hui Chew, Kang Sim, Akhil Ratan Misra, Pierfrancesco Sarti, Wolfgang Omlor, Giacomo Cecere, Finn Rabe, Philipp Homan, Annalisa Lella, Paul M. Thompson, Jessica A. Turner, Theo G. M. van Erp, John Suckling, Graham K. Murray

## Abstract

**Background:** Altered cerebral asymmetry has been hypothesized to contribute to psychosis, although the genetic mechanisms and diagnostic specificity remain unsubstantiated. Associations between frontotemporal sulcal asymmetry and auditory hallucinations suggest a symptom-dimensional relationship. We examined associations between cortical folding asymmetry and hallucination severity globally, regionally, and across networks.

**Methods:** We analyzed 1,592 patients with schizophrenia spectrum disorders from 17 sites via the ENIGMA consortium. Hallucination severity was assessed using items from the PANSS, SAPS, or BPRS. Five extrinsic and intrinsic cortical folding metrics were examined globally and regionally using the Destrieux atlas and across eight HCP-MMP1 networks. Harmonized mixed-effects models adjusted for age, sex, estimated total intracranial volume, and the average bilateral Euler number, with site as a random effect. False discovery rate (FDR) was applied.

**Results:** Gaussian curvature asymmetry showed the most significant associations with hallucination severity, involving superior temporal, insular, medial frontal-cingulate, lateral fissure, and calcarine regions. The strongest regional association involved the superior temporal sulcus (β = 0.37, SE = 0.02, FDR-adjusted *P* < 0.001), but no significant global association. Network analyses identified associations in the auditory, default mode, dorsal attention, and somatosensory networks, strongest in the dorsal attention network (β = -0.29, SE = 0.02, *P* < 0.001), while the auditory network showed a positive association (β = 0.09, SE = 0.02, *P* < 0.001).

**Conclusions:** Hallucination severity was associated with regional and network-level, but not global, Gaussian curvature asymmetry, extending the lateralization hypothesis towards a symptom-dimensional account of hallucinations involving regionally heterogeneous cortical expansion.

## Introduction

Crow’s *“Lateralization Hypothesis”* proposed that psychosis may reflect atypical cerebral asymmetry, linking language-related hemispheric specialization to schizophrenia and highlighting alterations in cerebral torque, insular and anterior cingulate asymmetry, frontotemporal gyrification, and temporal regions associated with positive symptoms (1-3). Despite limited support for some original predictions, increasing evidence suggests that altered cerebral lateralization may lack diagnostic specificity and instead represent a transdiagnostic and dimensional feature of psychosis, with associations reported between psychotic symptoms and reduced or altered lateralization of auditory and temporal cortical regions (4-6). Such alterations may arise from the combined effects of polygenic, environmental, developmental, and stochastic influences, rather than a single genetic mechanism as originally posited (6, 7).

Large-scale studies from the ENIGMA consortium have shown that human cerebral asymmetry is consistently observed across surface area, cortical thickness, and subcortical volume, emerges early in development, and remains relatively stable across adolescence, with only small effects of age and sex and no consistent association with handedness (8-10). In schizophrenia, ENIGMA analyses have identified small but significant alterations of cerebral asymmetry, with case-control status explaining approximately 7% of the variance across regional asymmetries in cortical thickness, surface area, and subcortical volume (11). However, reported associations between altered asymmetry and antipsychotic dose, comorbidities, symptom severity, and intelligence quotient have been inconsistent (11-13). Beyond surface area, cortical thickness and subcortical volume, deficits across the corpus callosum may contribute to altered cerebral asymmetry in schizophrenia by disrupting interhemispheric connectivity, while diffusion abnormalities in the left arcuate, inferior fronto-occipital, and superior longitudinal fasciculi have been associated with hallucinations and delusions (14, 15). Cortical folding abnormalities have likewise been reported in the superior temporal and middle frontal regions and around the Sylvian fissure in schizophrenia, with some alterations showing stronger associations with auditory hallucinations (14, 16-19). Reduced leftward asymmetry of the paracingulate sulcus and other frontal gyrification abnormalities have also been reported across schizophrenia and bipolar spectrum disorders (20, 21), while altered cortical thickness and local gyrification asymmetries has been reported in adolescent early-onset psychosis compared to healthy controls (22). Together, these findings suggest that altered cortical folding and hemispheric asymmetry may link fronto-temporo-limbic dysconnectivity to psychotic symptoms and may provide relatively stable markers of neurodevelopment, potentially complementing other brain structural measures that are more strongly influenced by age and sex (17, 23).

Cortical folding can be characterized by extrinsic and intrinsic curvature. Extrinsic curvature describes how the cortical surface folds within three-dimensional space, whereas intrinsic curvature characterizes surface geometry independently of how it is embedded. Intrinsic curvature has been proposed as a measure of differential tangential expansion, a major proposed mechanism underlying cortical folding (24, 25). Differential expansion varies across cortical regions, and hemispheric differences in expansion may contribute to regional asymmetries in cortical geometry (25, 26). Higher intrinsic curvature has also been proposed to reflect greater local integration and more extensive short-range tangential (horizontal) connections (24, 27). Intrinsic curvature is only partially related to local gyrification index, surface area, and cortical thickness, suggesting that it may capture complementary aspects of cortical morphology (28). Unlike other structural asymmetries, gyrification asymmetries show no consistent association with age or sex, although neither is consistently associated with handedness (8, 9, 26, 29). In schizophrenia, reduced intrinsic curvature and altered gyrification have been reported across frontal, cingulate, medial temporal, inferior occipital, and insular regions, including abnormalities in early-onset schizophrenia that are not consistently observed in cortical volume, area, or thickness (30-33). Whether hemispheric differences in intrinsic curvature are associated with specific psychotic symptoms remains largely unexplored.

Although large-scale, case-control studies have identified small but significant asymmetry in surface area, cortical thickness, and subcortical volume in schizophrenia (11, 13), most studies of cortical folding have used relatively small samples (18, 26, 33), and few have examined gyrification asymmetry as a transdiagnostic correlate of psychotic symptoms (17). Moreover, although previous studies have examined asymmetry in specific sulci and multimodal networks, including the auditory, salience, and default mode networks implicated in psychotic experiences (16, 21, 34, 35), few have jointly modelled associations between hallucination severity and asymmetry across multiple networks. Most previous studies have also relied on the FreeSurfer Desikan-Killiany atlas, whereas the Destrieux atlas provides finer anatomical delineation of cortical gyri and sulci (26, 36). Given the sensitivity of surface-based measures to reconstruction quality, accounting for image quality is also important (37).

Therefore, using individual-level data from the ENIGMA Schizophrenia Working Group, we aimed to comprehensively examine associations between hallucination severity and cortical folding asymmetries at global, regional, and multimodal network levels in schizophrenia spectrum disorders. We hypothesized that greater hallucination severity would be associated with altered cortical folding asymmetry, particularly in frontal, temporal, and insular regions at the regional level and in the auditory, salience, limbic, and default mode networks at the multimodal network level. Secondary analyses tested the robustness of these associations to nonlinear age effects, folding asymmetry-age and folding asymmetry-sex interactions, antipsychotic dose, illness duration, education, functioning, and intelligence quotient. By using large-scale, individual-level data, this study has enhanced statistical power compared to prior studies, and thus may improve the reproducibility and generalizability of findings (38), while testing a transdiagnostic, symptom-dimensional extension of the lateralization hypothesis of psychosis.

## Methods

### Participants and clinical assessments

T1-weighted structural magnetic resonance imaging (MRI) data were initially included from 17 sites. One individual was excluded because age information was unavailable, leaving 1,592 individuals with schizophrenia spectrum disorders, including schizophrenia, schizoaffective disorder, and acute psychotic disorders, diagnosed according to Diagnostic and Statistical Manual of Mental Disorders, or International Classification of Diseases. All participants had available T1-weighted structural MRI data, information on sex and age, and clinical measures of hallucination severity assessed using the Positive and Negative Syndrome Scale (PANSS) Hallucinatory Behavior item, Scale for the Assessment of Positive Symptoms (SAPS) Global Rating of Hallucinations, or Brief Psychiatric Rating Scale (BPRS) Hallucinatory Behavior item. Informed consent was obtained at each site, and study procedures were approved by the institutional ethics committees and conducted in accordance with local regulations.

The cohort had a mean age of 34.8 years (SD = 11.3); 1,037 participants (65.1%) were male. The median harmonized hallucination severity score was 2 (IQR = 3). Additional covariates, including antipsychotic dose in chlorpromazine equivalents, illness duration, years of education, Global Assessment of Functioning score, and intelligence quotient assessed using the Wechsler Adult Intelligence Scale, were available for subsets of participants and were included in secondary analyses. Demographic and clinical characteristics, including missing data for additional covariates, are presented in Table 1; site-specific information is provided in Table S1. A map of the contributing sites and the number of included patients is shown in Figure S1.

**Table 1.** Demographics and clinical information (overall)

| **Demographic and clinical profiles** |  |  |
|---|---|---|
| **Sample size (N)** | 1592 | **Missing value (N)** |
| **Age (mean, SD)** | 34.8 (11.3) | 0 |
| **Male (N, %)** | 1037 (65.1%) | 0 |
| **Hallucination severity scores\* (median, IQR)** | 2 (3) | 0 |
| **Antipsychotic dose (chlorpromazine equivalent; mean, SD)** | 403.6 (595.1) | 154 |
| **Duration of illness (years; mean, SD)** | 10.7 (10.9) | 89 |
| **Years of education (mean, SD)** | 11.7 (3.6) | 330 |
| **GAF (median, IQR)** | 50 (23) | 523 |
| **IQ (median, IQR)** | 100 (25.5) | 999 |

N = sample size; SD = standard deviation; IQR = interquartile range; IQ = intelligence quotient; GAF = Global Assessment of Functioning. \*Hallucination severity scores were derived from one of the following measures: Positive and Negative Syndrome Scale (PANSS) Hallucinatory Behavior item, Scale for the Assessment of Positive Symptoms (SAPS) Global Rating of Hallucinations, or Brief Psychiatric Rating Scale (BPRS) Hallucinatory Behavior item; scores were harmonized to a 1-7 scale.

### MRI acquisition, processing, quality control, and harmonization

All T1-weighted structural MRI scans were acquired locally and processed using FreeSurfer, including automated cortical reconstruction and parcellation with the standard recon-all pipeline (39). Site-specific scanner characteristics, acquisition parameters, slice orientation, and FreeSurfer versions are provided in Table S2. The Destrieux atlas, comprising 74 regions per hemisphere, was used because of its detailed delineation of cortical gyri and sulci (31). In addition, the HCP-MMP1 atlas (Human Connectome Project Multi-Modal Parcellation version 1.0) was used to parcellate 180 regions per hemisphere and assign them to eight multimodal networks: auditory, default mode, dorsal attention, frontoparietal, limbic, salience, somatosensory, and visual (40). The constituent regions of each network are detailed in the Supplementary Materials (Constituent Regions of the HCP-MMP1 Multimodal Networks).

Five cortical folding metrics from FreeSurfer were obtained: mean curvature (“meancurv”), Gaussian curvature (“gauscurv”), folding index (“foldind”), and curvature index (“curvind”), as well as the additionally calculated local gyrification index (“pial_lgi”) (41), were extracted. Extrinsic curvature can be characterized by mean curvature, folding index, and local gyrification index, whereas intrinsic curvature can be estimated using Gaussian curvature and curvature index. Regional surface area was also extracted for calculation of hemispheric and network-level measures. For the Destrieux atlas, hemispheric and network-level values were calculated across regions using surface-area-weighted means for mean curvature, Gaussian curvature, and local gyrification index, and sums for the folding and curvature indices since these measures already incorporate surface area integration.

Each site followed the ENIGMA quality-control protocol *(http://enigma.ini.usc.edu/protocols/imaging-protocols/)*, including outlier detection and visual inspection of cortical reconstruction and parcellation on T1-weighted images. Images with poor processing quality, inaccurate parcellation, or extreme outlier values were excluded at each site. All extracted imaging metrics and clinical information were then shared with the central analysis team for mega-analysis. R software (version 4.2.3; R Foundation for Statistical Computing, Vienna, Austria) was used by the central analysis team for harmonization, statistical analyses, and visualization.

To harmonize hallucination severity scores across sites, 11 of 17 sites used the PANSS Hallucinatory Behavior item, 4 used the SAPS Global Rating of Hallucinations, and 2 used the BPRS Hallucinatory Behavior item (Table S1). The harmonized hallucination severity score was defined on a 1-7 scale, corresponding to the original range of the PANSS and BPRS Hallucinatory Behavior items. SAPS scores, originally ranging from 0 to 5, were converted to the 1-7 scale using a previously validated conversion formula between SAPS Global Rating of Hallucinations and the PANSS Hallucinatory Behavior item (42).

Imaging metrics were harmonized separately for each hemisphere and metric on the full sample using the empirical Bayes ComBat method implemented in the combat.enigma R package (38). Harmonization was performed by the central analysis team to reduce potential site-related batch effects while preserving biological variation associated with age, sex, and hallucination severity. To assess residual site effects after harmonization, one-way analyses of covariance (ANCOVAs) were performed for each region and metric, with site as the factor and sex and age as covariates. Pre- and post-harmonization distributions were also visually inspected. No significant residual site effects were detected for any region or metric in either the Destrieux or HCP-MMP1 parcellations (all *P* > 0.05), and site-related dispersion was visually reduced after harmonization. Representative pre- and post-harmonization distributions for Gaussian curvature are shown in Figure S2.

### Asymmetry Index and primary analyses

For each cortical folding metric, hemispheric asymmetry was quantified using the revised asymmetry index (AI) 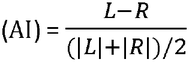 where L and R represent the corresponding left - and right - hemisphere metric values, respectively. The denominator was revised to normalize the magnitude of the bilateral measures while accommodating metrics that can take both positive and negative values following ComBat harmonisation, such as mean and Gaussian curvature, by incorporating their absolute values. This modification addresses a limitation of the conventional asymmetry index, which assumes strictly positive measures such as cortical thickness, surface area, and volume. A positive AI indicates a larger left - than right - hemisphere value, whereas a negative AI indicates a larger right - than left - hemisphere value. AI was coded as missing when either hemispheric value was unavailable. formulae for the cortical folding metrics, including mean curvature, Gaussian curvature, folding index, curvature index, and local gyrification index, are provided in the Supplementary Methods (Cortical Folding Metrics).

Primary analyses examined associations between cortical folding asymmetry and hallucination severity as the dependent variable using three complementary approaches: (1) regional analyses, using Destrieux atlas global and regional AIs in linear mixed-effects models; (2) correlation analyses, examining associations among AIs that were significantly associated with hallucination severity using residualised Pearson correlations; and (3) multivariable network analyses, using HCP-MMP1 multimodal network AIs in linear mixed-effects models. Mixed-effects models were fitted using the lmer function in the lmerTest R package (version 3.2.1), and Pearson correlations were calculated using the rcorr function in the Hmisc R package (version 5.1.0). All models were adjusted for sex, age, estimated intracranial volume (eTIV), and cortical reconstruction quality indexed by modified z-score of the average bilateral Euler number (mZ_Euler), with site included as a random intercept for residual site effects from eTIV and Euler numbers.

For the 74 regional AIs and global AI, separate models were fitted for each region, with standardized regression coefficients (β ), standard errors (SE), and marginal R^2^ (variance explained by fixed effects) were reported, with marginal R^2^ calculated using the performance R package (version 0.12.3). P values were corrected separately for each metric using the Benjamini-Hochberg false discovery rate (FDR_*P*) procedure using the stats R package. For the network AIs, a single multivariable model included all eight networks simultaneously to assess the association between hallucination severity and each network while controlling for the remaining networks and covariates. We reported β, SE, marginal R^2^, FDR-corrected P values (FDR_P), and variance inflation factor (VIF) to assess multicollinearity. Detailed model specifications and variable definitions are provided in the Supplementary Methods (Analysis Variables and Formulae).

### Secondary and sensitivity analyses

Secondary analyses examined whether the associations between regional AI and hallucination severity were robust to additional covariates and interactions. For regions and metrics showing significant associations in the primary analyses, models were extended separately to include a quadratic age term (age^2^), AI-by-age interaction, AI-by-sex interaction, antipsychotic dose in chlorpromazine equivalents, illness duration, years of education, Global Assessment of Functioning score, or intelligence quotient.

Sensitivity analyses assessed the robustness and specificity of the primary findings. First, leave-one-site-out analyses repeated the regional mixed-effects models for significant AI associations after sequentially excluding each of the 17 sites. Second, unilateral regional analyses replaced the regional AI with the corresponding left - or right - hemisphere metric to assess hemispheric contributions to observed AI associations. Standardized regression coefficients were reported for the unilateral analyses. Detailed model specifications for the secondary and sensitivity analyses are provided in the Supplementary Methods (Analyses Variables and Formulae).

## Results

### Global and regional associations between hallucinations and cortical folding asymmetries

At the global level, hallucination severity was negatively associated with asymmetry in the folding index (β = -0.10, SE = 0.03, FDR-*P* = 0.002) and curvature index (β = -0.12, SE = 0.02, FDR-*P* < 0.001), but not Gaussian curvature, mean curvature or local gyrification index. Significant regional associations were observed for Gaussian curvature (17 regions), folding index (9 regions), and curvature index (6 regions), but not mean curvature or local gyrification index.

For Gaussian curvature asymmetry, positive associations were observed in superior temporal, medial frontal, and cingulate regions, whereas negative associations were observed in the posterior lateral fissure, insula, inferior and medial temporal, and calcarine regions (Figures 1A and 2A). The strongest associations were observed in the superior temporal sulcus (β = 0.37, SE = 0.02, FDR-P < 0.001) and posterior lateral fissure (β = -0.27, SE = 0.02, FDR-*P* < 0.001). For folding index asymmetry, positive associations were observed in cingulate and anterior insular regions, whereas negative associations were observed in the transverse temporal sulcus, short insular sulcus, and global asymmetry (Figures 1B and 2B). The strongest associations were observed in the ventral posterior cingulate gyrus (β = 0.20, SE = 0.02, FDR-*P* < 0.001) and transverse temporal sulcus ( β = -0.24, SE = 0.02, FDR-*P* < 0.001). For curvature index asymmetry, positive associations were observed in cingulate and insular regions, whereas negative associations were observed in postcentral, subcallosal, planum polare, and anterior insular regions, as well as global curvature index asymmetry. The strongest associations were observed in the posterior ventral cingulate (β = 0.22, SE = 0.02, FDR-P < 0.001) and postcentral gyri (β = -0.25, SE = 0.03, FDR-P < 0.001) (Figures 1C and 2C). Forest plots and maps of regions showing significant associations are shown in Figures 1 and 2, respectively, with detailed results in Table 2.

**Table 2.** Significant associations between hallucinations and brain region asymmetries.

| **Metric** | **Region** | **N** | **Mean AI (SD)** | **Standardized β (SE)** |  |  | **Marginal R<sup>2</sup>** | ***P_FDR*** |
|  |  |  |  | **AI** | **Left** | **Right** |  |  |
|---|---|---|---|---|---|---|---|---|
| **Gaussian Curvature** | G_and_S_occipital_inf | 1592 | 0.26 (0.82) | **-0.10 (0.03)** | 0.05 (0.03) | **0.09 (0.03)** | 1.3% | 0.001*** |
|  | G_and_S_paracentral | 1590 | -0.05 (0.40) | **0.08 (0.02)** | 0.08 (0.03) | 0.05 (0.03) | 1.0% | 0.007** |
|  | G_and_S_cingul.Mid.Ant | 1592 | -0.18 (0.59) | **0.12 (0.02)** | **0.12 (0.03)** | 0.05 (0.03) | 1.8% | <0.001*** |
|  | G_cingul.Post.ventral | 1590 | -0.10 (0.64) | **0.13 (0.02)** | **0.11 (0.03)** | 0.03 (0.03) | 2.1% | <0.001*** |
|  | G_front_sup | 1592 | 0.22 (0.78) | **0.08 (0.03)** | 0.05 (0.03) | -0.04 (0.03) | 1.1% | 0.013* |
|  | G_Ins_lg_and_S_cent_ins | 1588 | 0.07 (0.86) | **-0.11 (0.02)** | -0.04 (0.02) | 0.06 (0.02) | 1.7% | <0.001*** |
|  | G_insular_short | 1591 | -0.06 (0.84) | **-0.21 (0.02)** | **-0.10 (0.02)** | **0.08 (0.02)** | 4.6% | <0.001*** |
|  | G_oc.temp_med.Parahip | 1592 | -0.13 (0.62) | **-0.08 (0.02)** | -0.03 (0.03) | 0.03 (0.03) | 1.0% | 0.011* |
|  | G_rectus | 1590 | 0.06 (0.58) | **-0.08 (0.02)** | 0.05 (0.02) | **0.08 (0.02)** | 1.1% | 0.003** |
|  | G_temp_sup.Plan_polar | 1592 | 0.14 (1.03) | **-0.12 (0.02)** | 0.01 (0.03) | 0.07 (0.03) | 1.9% | <0.001*** |
|  | G_temporal_inf | 1592 | 0.27(0.92) | **-0.16 (0.02)** | 0.03 (0.03) | **0.17 (0.03)** | 2.8% | <0.001*** |
|  | Lat_Fis.post | 1592 | 0.27 (0.81) | **-0.27 (0.02)** | 0.01 (0.03) | **0.21 (0.03)** | 6.8% | <0.001*** |
|  | S_calcarine | 1591 | -0.01 (0.33) | **-0.09 (0.02)** | 0.03 (0.03) | **0.08 (0.03)** | 1.1% | 0.003** |
|  | S_circular_insula_ant | 1592 | 0.12 (0.92) | **-0.07 (0.02)** | 0.05 (0.03) | **0.08 (0.03)** | 0.9% | 0.026* |
|  | S_circular_insula_sup | 1592 | 0.01 (0.45) | **-0.08 (0.02)** | 0.01 (0.03) | **0.07 (0.03)** | 1.1% | 0.006** |
|  | S_orbital_med.olfact | 1592 | 0.38 (1.08) | **-0.11 (0.03)** | -0.03 (0.02) | **0.06 (0.03)** | 1.4% | <0.001*** |
|  | S_temporal_sup | 1592 | 0.30 (0.85) | **0.37 (0.02)** | 0.01 (0.03) | **-0.26 (0.03)** | 12.5% | <0.001*** |
|  | Hemispheric | 1592 | 0.01 (0.11) | 0.01 (0.03) | 0.06 (0.03) | 0.05 (0.03) | 0.5% | 0.818 |
| **Folding Index** | G_and_S_cingul.Mid.Ant | 1592 | -0.03 (0.79) | **0.07 (0.02)** | -0.01 (0.02) | -0.05 (0.02) | 0.9% | 0.047* |
|  | G_cingul.Post.ventral | 1589 | -0.22 (1.03) | **0.20 (0.02)** | **0.16 (0.02)** | -0.04 (0.02) | 4.1% | <0.001*** |
|  | G_front_middle | 1591 | 0.10 (0.31) | **-0.07 (0.02)** | 0 (0.03) | 0.03 (0.03) | 0.9% | 0.043* |
|  | G_insular_short | 1590 | 0.28 (1.12) | **-0.16 (0.02)** | 0 (0.02) | **0.13 (0.02)** | 3.0% | <0.001*** |
|  | G_subcallosal | 1531 | 0.38 (1.11) | **-0.09 (0.02)** | -0.03 (0.02) | 0.01 (0.02) | 1.4% | 0.005** |
|  | G_temp_sup.Plan_polar | 1592 | 0.21 (1.42) | **-0.15 (0.02)** | 0 (0.03) | **0.08 (0.02)** | 2.7% | <0.001*** |
|  | S_calcarine | 1587 | 0.03 (0.65) | **-0.07 (0.02)** | -0.04 (0.02) | 0 (0.02) | 1.0% | 0.018* |
|  | S_circular_insula_ant | 1591 | 0.10 (1.17) | **0.19 (0.02)** | 0.01 (0.03) | **-0.11 (0.02)** | 3.9% | <0.001*** |
|  | S_temporal_transverse | 1568 | 0.50 (1.26) | **-0.24 (0.02)** | 0.01 (0.02) | **0.23 (0.02)** | 5.7% | <0.001*** |
|  | Hemispheric | 1592 | 0 (0.08) | **-0.10 (0.03)** | -0.01 (0.03) | 0.02 (0.03) | 1.2% | 0.002** |
| **Curvature Index** | G_cingul.Post.ventral | 1591 | -0.19 (0.98) | **0.22 (0.02)** | **0.18 (0.03)** | 0 (0.03) | 5.2% | <0.001*** |
|  | G_Ins_lg_and_S_cent_ins | 1592 | 0.10 (1.09) | **0.07 (0.02)** | 0.06 (0.02) | 0.02 (0.02) | 0.9% | 0.044* |
|  | G_postcentral | 1592 | -0.24 (1.03) | **-0.25 (0.03)** | **-0.16 (0.03)** | 0.02 (0.03) | 6.0% | <0.001*** |
|  | G_subcallosal | 1545 | 0.06 (1.32) | **-0.19 (0.02)** | **-0.15 (0.02)** | -0.01 (0.02) | 4.2% | <0.001*** |
|  | G_temp_sup.Plan_polar | 1592 | 0.14 (1.18) | **-0.16 (0.03)** | 0.03 (0.03) | 0.08 (0.02) | 2.9% | <0.001*** |
|  | S_circular_insula_ant | 1592 | 0.09 (1.02) | **-0.14 (0.02)** | 0.02 (0.03) | **0.09 (0.03)** | 2.3% | <0.001*** |
|  | Hemispheric | 1592 | 0 (0.06) | **-0.12 (0.02)** | -0.02 (0.03) | 0.04 (0.03) | 1.9% | <0.001*** |

N = sample size; AI = asymmetry index; SD = standard deviation; β = standardized regression coefficient; SE = standard error; Left = left hemisphere; Right = right hemisphere; Marginal R<sup>2</sup> = variance explained by the fixed effects; P\_FDR = false discovery rate (FDR)-corrected P value. Note: **Bold** indicates associations that remained significant after FDR correction (*P*\_FDR < 0.05). Asterisks denote nominal significance (*P*\_FDR < 0.05\*, *P*\_FDR ≤ 0.01\*\*, *P*\_FDR ≤ 0.001\*\*\*). The region names correspond to the Destrieux cortical atlas abbreviations.
The region of interest (ROI) names corresponding to the Destrieux cortical atlas abbreviations are as follows: G\_and\_S\_occipital\_inf: inferior occipital gyrus and sulcus; G\_and\_S\_paracentral: paracentral gyrus and sulcus; G\_and\_S\_cingul.Mid.Ant: middle-anterior cingulate gyrus and sulcus; G\_cingul.Post.ventral: ventral posterior cingulate gyrus; G\_front\_middle: middle frontal gyrus; G\_front\_sup: superior frontal gyrus; G\_Ins\_lg\_and\_S\_cent\_ins: long insular gyrus and central sulcus of the insula; G\_insular\_short: short insular gyri; G\_oc.temp\_med.Parahip: medial occipito-temporal gyrus (parahippocampal part); G\_postcentral: postcentral gyrus; G\_rectus: gyrus rectus; G\_subcallosal: subcallosal gyrus; G\_temp\_sup.Plan\_polar: planum polare of the superior temporal gyrus; G\_temporal\_inf: inferior temporal gyrus; Lat\_Fis.post: posterior ramus of the lateral fissure; S\_calcarine: calcarine sulcus; S\_circular\_insula\_ant: anterior circular sulcus of the insula; S\_circular\_insula\_sup: superior circular sulcus of the insula; S\_orbital\_med.olfact: medial orbital (olfactory) sulcus; S\_temporal\_sup: superior temporal sulcus; S\_temporal\_transverse: transverse temporal sulcus; and Hemispheric, hemispheric margin.

**Figure 1.**
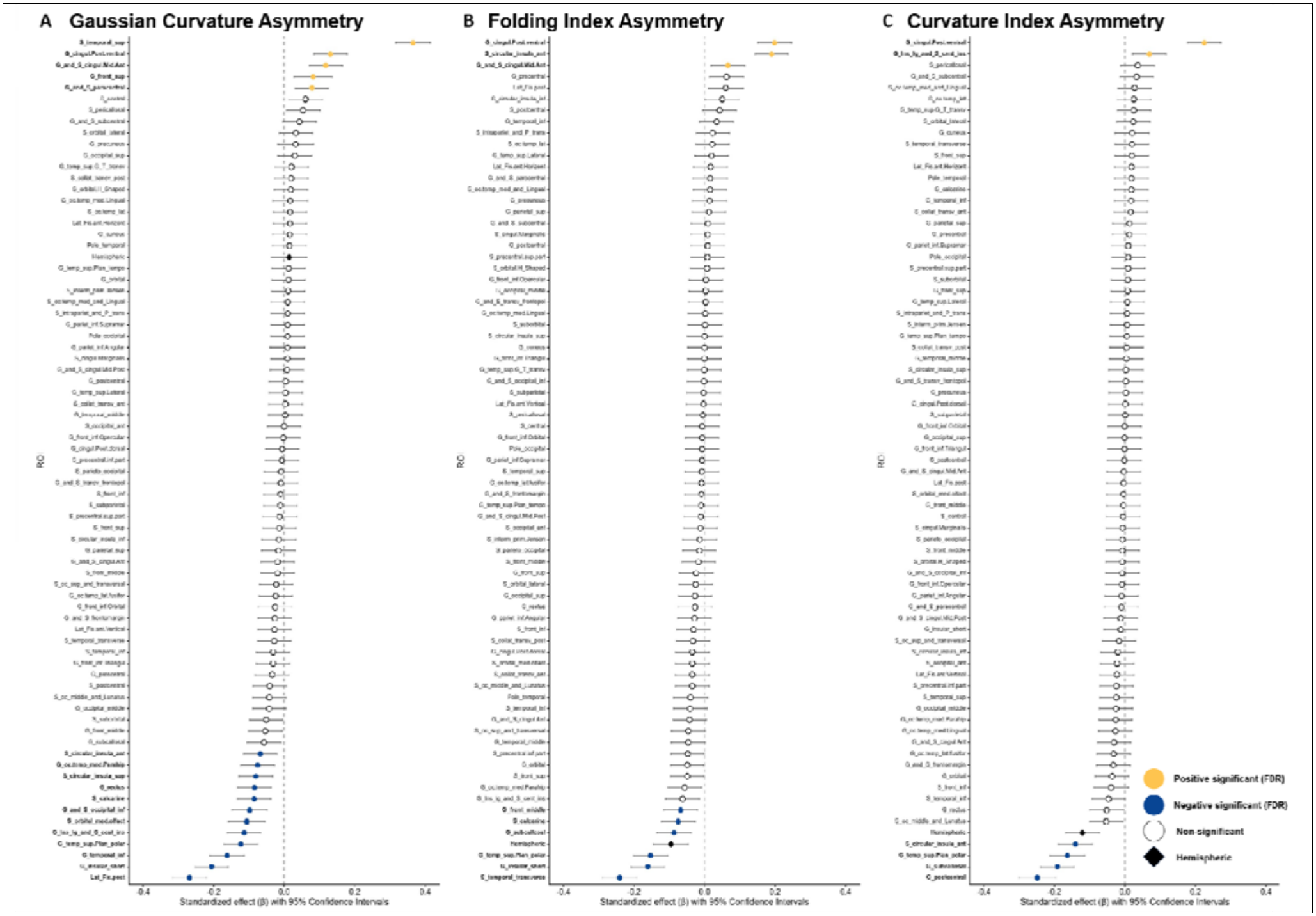
Associations between hallucinations and asymmetry indices of Gaussian curvature (A), folding index (B), and curvature index (C). Orange circles indicate regions with positive associations that survived false discovery rate (FDR) correction (*P*_FDR < 0.05), blue circles indicate regions with negative associations that survived FDR correction, and white circles indicate non-significant regions. Black diamonds denote hemispheric asymmetry indices. All results are presented as standardized regression coefficients (β) with 95% confidence intervals. The region of interest (ROI) names correspond to the Destrieux cortical atlas abbreviations.

**Figure 2.**
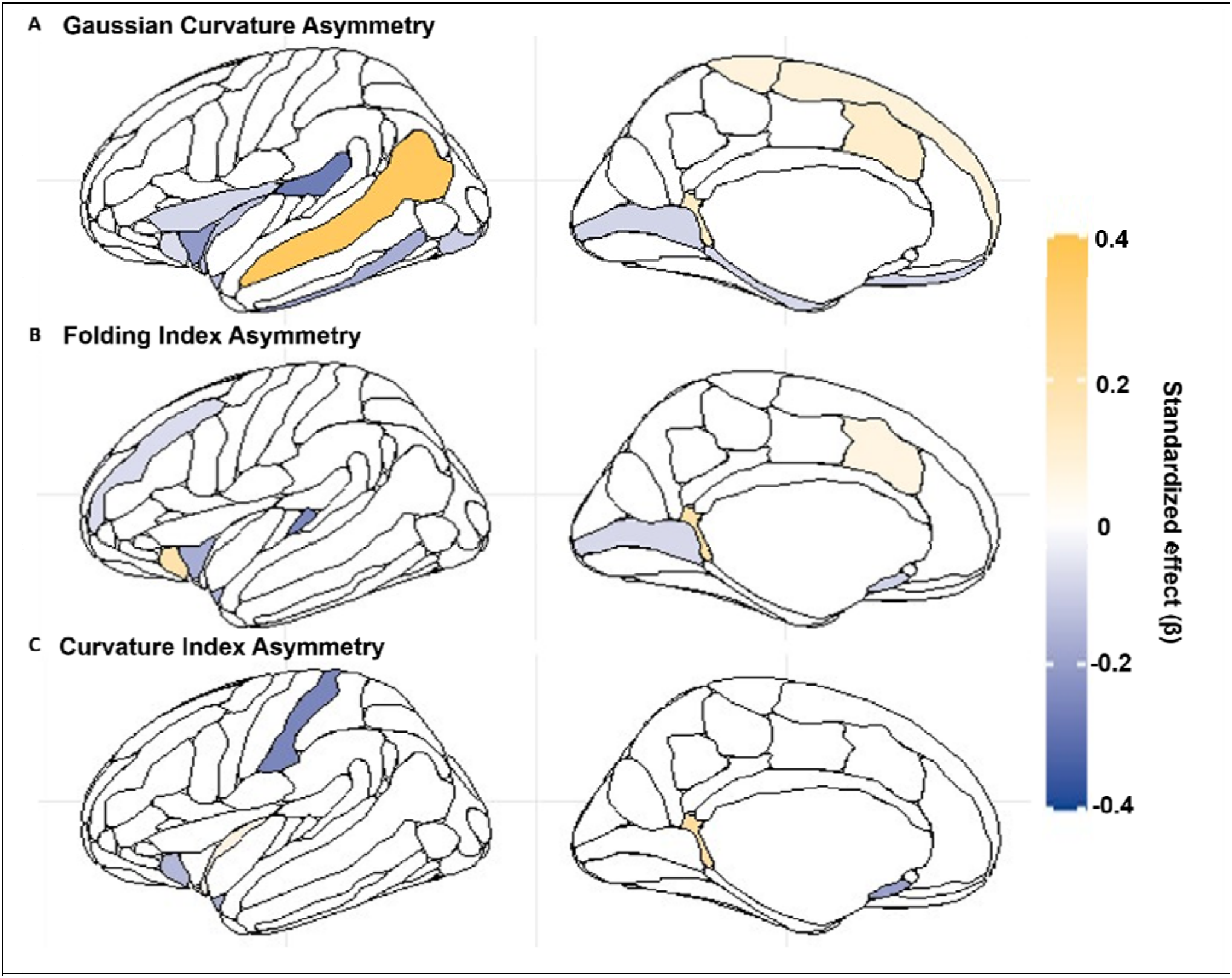
Cortical maps of regions showing significant associations between hallucinations and asymmetry indices of Gaussian curvature (A), folding index (B), and curvature index (C) based on the Destrieux atlas. Standardized regression coefficients (β) are displayed on a color scale ranging from orange (positive associations; β = 0.4) to blue (negative associations; β = -0.4). Only regions surviving false discovery rate (FDR) correction *(P_* FDR < 0.05) are colored; non-significant regions are shown in white. Lateral (left) and medial (right) views of each hemisphere are displayed. The region of interest (ROI) names correspond to the Destrieux cortical atlas abbreviations.

Significant regional asymmetries showed more extensive correlations among intrinsic curvature measures (Gaussian curvature and curvature index) than with the folding index, an extrinsic curvature measure. Among the significant regional associations, Gaussian curvature asymmetry in the superior temporal sulcus was correlated with Gaussian curvature asymmetry in the superior frontal region (r = 0.41, FDR-*P* < 0.001) and curvature index asymmetry in the postcentral gyrus (r = -0.33, FDR-*P* < 0.001) (Figure 3).

**Figure 3.**
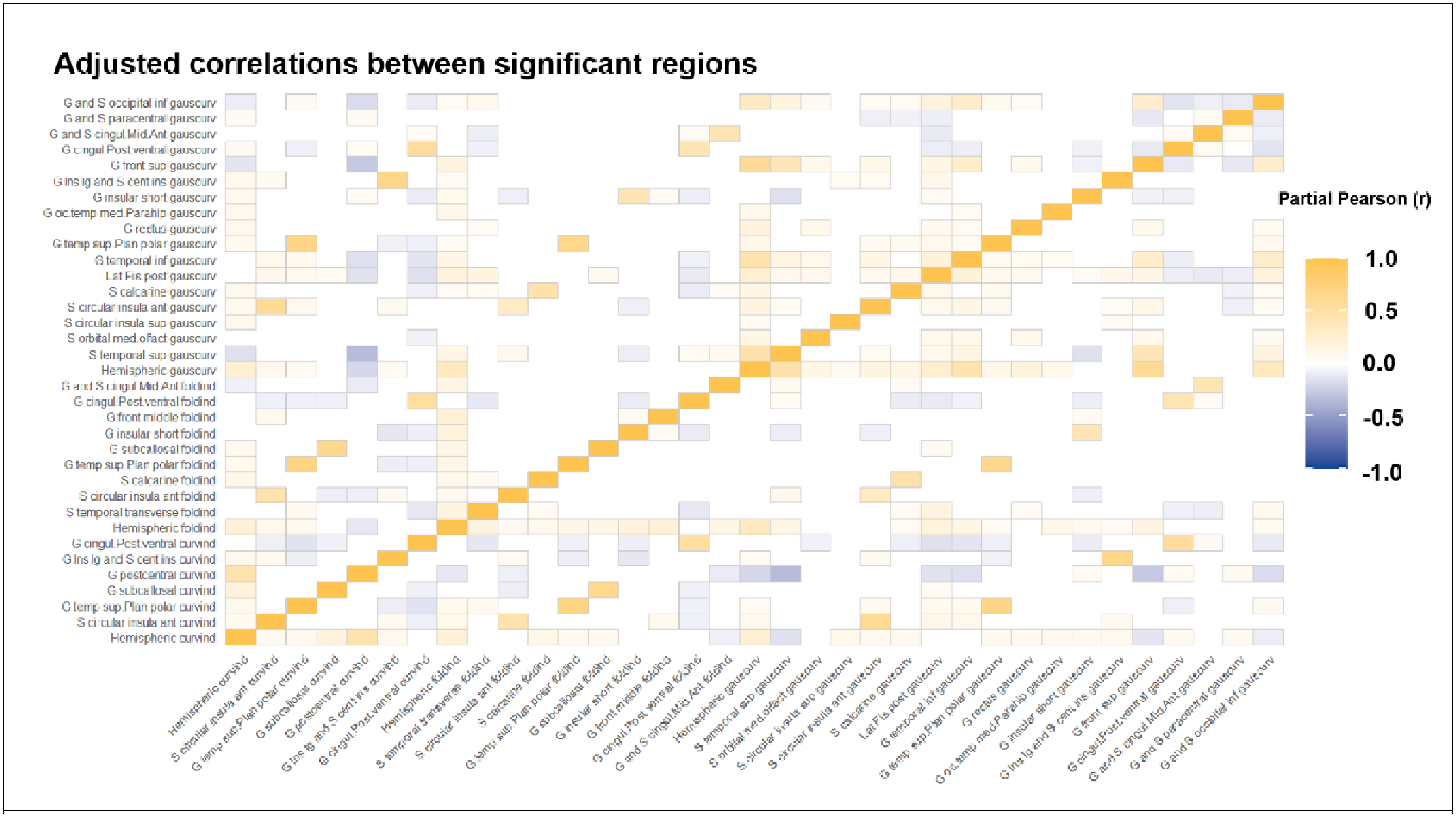
Correlations among significant regional asymmetry indices of Gaussian curvature, folding index, and curvature index. Adjusted Pearson correlation coefficients (r) are displayed on a color scale ranging from orange (positive correlations; r= 1) to blue (negative correlations; r=-1). Only correlations surviving false discovery rate (FDR) correction (*P*_FDR < 0.05) are colored; non-significant correlations are shown in white. Correlations were adjusted for sex, age, estimated intracranial volume, and average Euler number as fixed effects, with site included as a random effect. Region of interest (ROI) names correspond to the Destrieux cortical atlas abbreviations. gauscurv = Gaussian curvature; foldind = folding index; curvind = curvature index.

### Associations between hallucinations and network-level asymmetries

Multivariable analyses identified significant associations between hallucination severity and network asymmetries in Gaussian curvature and folding index, but not mean curvature, curvature index, or local gyrification index. For Gaussian curvature, default mode, dorsal attention, and somatosensory network asymmetries showed negative associations, with the strongest association in the dorsal attention network (β = -0.29, SE = 0.02, P_FDR < 0.001), whereas auditory network asymmetry showed a positive association (β = 0.09, SE = 0.02, P_FDR < 0.001). For folding index, dorsal attention network asymmetry showed negative associations (β = -0.11; SE = 0.02; *P*_FDR < 0.001). No substantial multicollinearity was detected (VIF = 1.03-1.24). Detailed results are provided in Table 3.

**Table 3.**
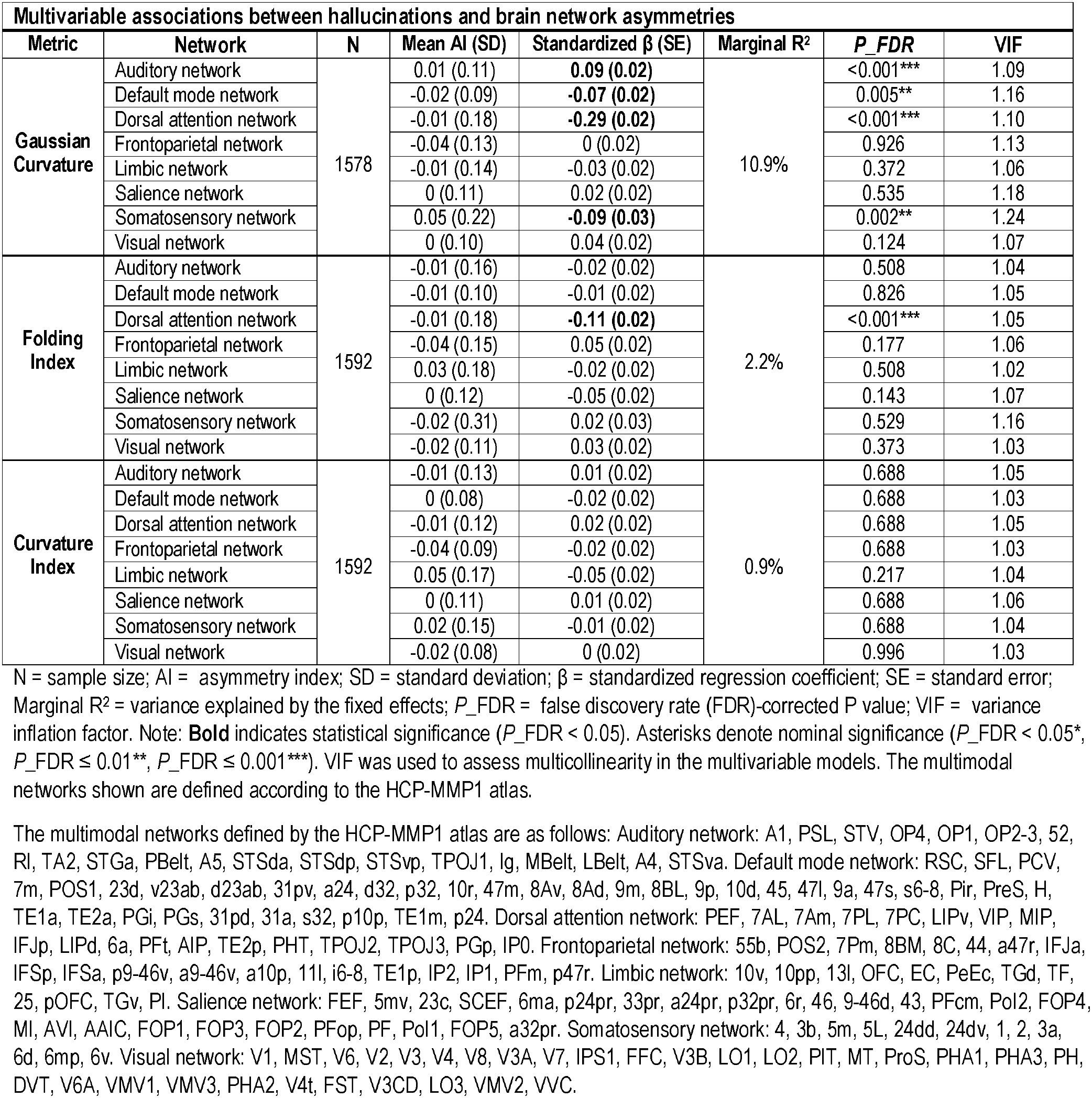
Multivariable associations between hallucinations and brain network asymmetries.

| **Metric** | **Network** | **N** | **Mean AI (SD)** | **Standardized β (SE)** | **Marginal R<sup>2</sup>** | ***P_FDR*** | **VIF** |
|---|---|---|---|---|---|---|---|
| **Gaussian Curvature** | Auditory network | 1578 | 0.01 (0.11) | **0.09 (0.02)** | 10.9% | <0.001*** | 1.09 |
|  | Default mode network |  | -0.02 (0.09) | **-0.07 (0.02)** |  | 0.005** | 1.16 |
|  | Dorsal attention network |  | -0.01 (0.18) | **-0.29 (0.02)** |  | <0.001*** | 1.10 |
|  | Frontoparietal network |  | -0.04 (0.13) | 0 (0.02) |  | 0.926 | 1.13 |
|  | Limbic network |  | -0.01 (0.14) | -0.03 (0.02) |  | 0.372 | 1.06 |
|  | Salience network |  | 0 (0.11) | 0.02 (0.02) |  | 0.535 | 1.18 |
|  | Somatosensory network |  | 0.05 (0.22) | **-0.09 (0.03)** |  | 0.002** | 1.24 |
|  | Visual network |  | 0 (0.10) | 0.04 (0.02) |  | 0.124 | 1.07 |
| **Folding Index** | Auditory network | 1592 | -0.01 (0.16) | -0.02 (0.02) | 2.2% | 0.508 | 1.04 |
|  | Default mode network |  | -0.01 (0.10) | -0.01 (0.02) |  | 0.826 | 1.05 |
|  | Dorsal attention network |  | -0.01 (0.18) | **-0.11 (0.02)** |  | <0.001*** | 1.05 |
|  | Frontoparietal network |  | -0.04 (0.15) | 0.05 (0.02) |  | 0.177 | 1.06 |
|  | Limbic network |  | 0.03 (0.18) | -0.02 (0.02) |  | 0.508 | 1.02 |
|  | Salience network |  | 0 (0.12) | -0.05 (0.02) |  | 0.143 | 1.07 |
|  | Somatosensory network |  | -0.02 (0.31) | 0.02 (0.03) |  | 0.529 | 1.16 |
|  | Visual network |  | -0.02 (0.11) | 0.03 (0.02) |  | 0.373 | 1.03 |
| **Curvature Index** | Auditory network | 1592 | -0.01 (0.13) | 0.01 (0.02) | 0.9% | 0.688 | 1.05 |
|  | Default mode network |  | 0 (0.08) | -0.02 (0.02) |  | 0.688 | 1.03 |
|  | Dorsal attention network |  | -0.01 (0.12) | 0.02 (0.02) |  | 0.688 | 1.05 |
|  | Frontoparietal network |  | -0.04 (0.09) | -0.02 (0.02) |  | 0.688 | 1.03 |
|  | Limbic network |  | 0.05 (0.17) | -0.05 (0.02) |  | 0.217 | 1.04 |
|  | Salience network |  | 0 (0.11) | 0.01 (0.02) |  | 0.688 | 1.06 |
|  | Somatosensory network |  | 0.02 (0.15) | -0.01 (0.02) |  | 0.688 | 1.04 |
|  | Visual network |  | -0.02 (0.08) | 0 (0.02) |  | 0.996 | 1.03 |

N = sample size; AI = asymmetry index; SD = standard deviation; β = standardized regression coefficient; SE = standard error; Marginal R<sup>2</sup> = variance explained by the fixed effects; *P*\_FDR = false discovery rate (FDR)-corrected P value; VIF = variance inflation factor. Note: **Bold** indicates statistical significance (*P*\_FDR < 0.05). Asterisks denote nominal significance (*P*\_FDR < 0.05\*, *P*\_FDR ≤ 0.01\*\*, *P*\_FDR ≤ 0.001\*\*\*). VIF was used to assess multicollinearity in the multivariable models. The multimodal networks shown are defined according to the HCP-MMP1 atlas.
The multimodal networks defined by the HCP-MMP1 atlas are as follows: Auditory network: A1, PSL, STV, OP4, OP1, OP2-3, 52, RI, TA2, STGa, PBelt, A5, STSda, STSdp, STSvp, TPOJ1, Ig, MBelt, LBelt, A4, STSva. Default mode network: RSC, SFL, PCV, 7m, POS1, 23d, v23ab, d23ab, 31pv, a24, d32, p32, 10r, 47m, 8Av, 8Ad, 9m, 8BL, 9p, 10d, 45, 47l, 9a, 47s, s6-8, Pir, PreS, H, TE1a, TE2a, PGi, PGs, 31pd, 31a, s32, p10p, TE1m, p24. Dorsal attention network: PEF, 7AL, 7Am, 7PL, 7PC, LIPv, VIP, MIP, IFJp, LIPd, 6a, PFt, AIP, TE2p, PHT, TPOJ2, TPOJ3, PGp, IP0. Frontoparietal network: 55b, POS2, 7Pm, 8BM, 8C, 44, a47r, IFJa, IFSp, IFSa, p9-46v, a9-46v, a10p, 11l, i6-8, TE1p, IP2, IP1, PFm, p47r. Limbic network: 10v, 10pp, 13l, OFC, EC, PeEc, TGd, TF, 25, pOFC, TGv, PI. Salience network: FEF, 5mv, 23c, SCEF, 6ma, p24pr, 33pr, a24pr, p32pr, 6r, 46, 9-46d, 43, PFcm, PoI2, FOP4, MI, AVI, AAIC, FOP1, FOP3, FOP2, PFop, PF, PoI1, FOP5, a32pr. Somatosensory network: 4, 3b, 5m, 5L, 24dd, 24dv, 1, 2, 3a, 6d, 6mp, 6v. Visual network: V1, MST, V6, V2, V3, V4, V8, V3A, V7, IPS1, FFC, V3B, LO1, LO2, PIT, MT, ProS, PHA1, PHA3, PH, DVT, V6A, VMV1, VMV3, PHA2, V4t, FST, V3CD, LO3, VMV2, VVC.

### Secondary and sensitivity analyses

After adjustment for additional covariates and interaction terms, most regional associations remained significant, including Gaussian curvature asymmetry in the superior temporal sulcus (β = 0.36-0.38, SE = 0.02-0.04, all FDR-*P* < 0.001; Table 4).

**Table 4.** Secondary analyses: significant associations between hallucinations and brain region asymmetries with additional covariates (Standardized β, standard error)

| **Metric** | **Region** | **Age<sup>2</sup>** | **Age: Hallucinations** | **Sex: Hallucinations** | **Antipsychotic dose** | **Duration of illness** | **Years of education** | **Global Assessment of Functioning (GAF)** | **Intelligence quotient (IQ)** |
|---|---|---|---|---|---|---|---|---|---|
| **Gaussian Curvature** | G_and_S_occipital_inf | **-0.09 (0.03)** | **-0.09 (0.03)** | **-0.12 (0.03)** | **-0.10 (0.03)** | **-0.10 (0.03)** | **-0.10 (0.03)** | -0.07 (0.03) | -0.03 (0.04) |
|  | G_and_S_paracentral | **0.08 (0.02)** | **0.09 (0.02)** | **0.09 (0.03)** | **0.08 (0.03)** | **0.07 (0.03)** | **0.07 (0.03)** | **0.08 (0.03)** | 0.04 (0.04) |
|  | G_and_S_cingul.Mid.Ant | **0.12 (0.02)** | **0.12 (0.02)** | **0.12 (0.03)** | **0.13 (0.03)** | **0.12 (0.02)** | **0.11 (0.03)** | **0.12 (0.03)** | **0.13 (0.04)** |
|  | G_cingul.Post.ventral | **0.13 (0.02)** | **0.13 (0.02)** | **0.12 (0.03)** | **0.14 (0.03)** | **0.13 (0.02)** | **0.13 (0.03)** | **0.11 (0.03)** | 0.09 (0.04) |
|  | G_front_sup | **0.09 (0.02)** | **0.08 (0.03)** | **0.12 (0.03)** | **0.11 (0.03)** | **0.07 (0.03)** | 0.08 (0.03) | **0.10 (0.03)** | **0.14 (0.05)** |
|  | G_Ins_lg_and_S_cent_ins | **-0.11 (0.02)** | **-0.11 (0.02)** | **-0.13 (0.03)** | **-0.12 (0.03)** | **-0.10 (0.02)** | **-0.11 (0.03)** | **-0.09 (0.03)** | **-0.11 (0.04)** |
|  | G_insular_short | **-0.20 (0.02)** | **-0.20 (0.02)** | **-0.23 (0.03)** | **-0.21 (0.03)** | **-0.21 (0.02)** | **-0.20 (0.03)** | **-0.21 (0.03)** | **-0.18 (0.04)** |
|  | G_oc.temp_med.Parahip | **-0.08 (0.02)** | **-0.07 (0.02)** | -0.07 (0.03) | **-0.07 (0.03)** | **-0.07 (0.03)** | -0.06 (0.03) | -0.07 (0.03) | -0.10 (0.04) |
|  | G_rectus | **-0.08 (0.02)** | **-0.08 (0.02)** | **-0.11 (0.03)** | **-0.08 (0.03)** | **-0.09 (0.03)** | **-0.09 (0.03)** | **-0.10 (0.03)** | -0.05 (0.04) |
|  | G_temp_sup.Plan_polar | **-0.12 (0.02)** | **-0.12 (0.02)** | **-0.12 (0.03)** | **-0.13 (0.03)** | **-0.11 (0.03)** | **-0.14 (0.03)** | **-0.10 (0.03)** | -0.09 (0.04) |
|  | G_temporal_inf | **-0.16 (0.02)** | **-0.16 (0.02)** | **-0.15 (0.03)** | **-0.16 (0.03)** | **-0.16 (0.03)** | **-0.15 (0.03)** | **-0.14 (0.03)** | **-0.15 (0.04)** |
|  | Lat_Fis.post | **-0.27 (0.02)** | **-0.27 (0.02)** | **-0.24 (0.03)** | **-0.28 (0.03)** | **-0.27 (0.03)** | **-0.27 (0.03)** | **-0.23 (0.03)** | **-0.22 (0.04)** |
|  | S_calcarine | **-0.09 (0.02)** | **-0.09 (0.02)** | **-0.12 (0.03)** | **-0.09 (0.03)** | **-0.07 (0.03)** | **-0.10 (0.03)** | **-0.09 (0.03)** | -0.05 (0.04) |
|  | S_circular_insula_ant | **-0.07 (0.02)** | **-0.07 (0.02)** | -0.07 (0.03) | **-0.07 (0.03)** | -0.05 (0.03) | **-0.07 (0.03)** | -0.06 (0.03) | -0.06 (0.04) |
|  | S_circular_insula_sup | **-0.08 (0.02)** | **-0.09 (0.03)** | **-0.10 (0.03)** | **-0.09 (0.03)** | **-0.08 (0.03)** | **-0.08 (0.03)** | **-0.08 (0.03)** | -0.08 (0.04) |
|  | S_orbital_med.olfact | **-0.11 (0.03)** | **-0.11 (0.03)** | **-0.09 (0.03)** | **-0.11 (0.03)** | **-0.11 (0.03)** | **-0.11 (0.03)** | **-0.09 (0.03)** | -0.10 (0.04) |
|  | S_temporal_sup | **0.37 (0.02)** | **0.37 (0.02)** | **0.36 (0.03)** | **0.39 (0.03)** | **0.37 (0.03)** | **0.36 (0.03)** | **0.37 (0.03)** | **0.38 (0.04)** |
|  | Hemispheric | 0.02 (0.03) | 0.01 (0.03) | 0.02 (0.03) | 0.04 (0.03) | 0.01 (0.03) | 0.01 (0.03) | 0.04 (0.03) | 0.05 (0.04) |
| **Folding Index** | G_and_S_cingul.Mid.Ant | 0.07 (0.02) | **0.07 (0.02)** | 0.06 (0.03) | **0.08 (0.03)** | 0.06 (0.02) | 0.04 (0.03) | 0.07 (0.03) | 0.09 (0.04) |
|  | G_cingul.Post.ventral | **0.20 (0.02)** | **0.20 (0.02)** | **0.21 (0.03)** | **0.21 (0.03)** | **0.20 (0.03)** | **0.19 (0.03)** | **0.16 (0.03)** | 0.11 (0.04) |
|  | G_front_middle | **-0.07 (0.02)** | **-0.07 (0.02)** | -0.08 (0.03) | **-0.07 (0.03)** | -0.07 (0.02) | -0.07 (0.03) | -0.08 (0.03) | **-0.11 (0.04)** |
|  | G_insular_short | **-0.16 (0.02)** | **-0.16 (0.02)** | **-0.17 (0.03)** | **-0.17 (0.03)** | **-0.17 (0.03)** | **-0.15 (0.03)** | **-0.15 (0.03)** | **-0.18 (0.04)** |
|  | G_subcallosal | **-0.09 (0.02)** | **-0.09 (0.02)** | -0.08 (0.03) | **-0.09 (0.03)** | **-0.09 (0.03)** | -0.07 (0.03) | -0.04 (0.03) | -0.06 (0.04) |
|  | G_temp_sup.Plan_polar | **-0.15 (0.02)** | **-0.15 (0.02)** | **-0.13 (0.03)** | **-0.16 (0.03)** | **-0.15 (0.03)** | **-0.16 (0.03)** | **-0.11 (0.03)** | **-0.15 (0.04)** |
|  | S_calcarine | **-0.08 (0.02)** | **-0.08 (0.02)** | **-0.10 (0.03)** | **-0.08 (0.03)** | -0.07 (0.02) | **-0.09 (0.03)** | **-0.08 (0.03)** | -0.02 (0.04) |
|  | S_circular_insula_ant | **0.19 (0.02)** | **0.19 (0.02)** | **0.20 (0.03)** | **0.20 (0.02)** | **0.20 (0.02)** | **0.19 (0.03)** | **0.20 (0.03)** | **0.18 (0.04)** |
|  | S_temporal_transverse | **-0.24 (0.02)** | **-0.24 (0.02)** | **-0.24 (0.03)** | **-0.25 (0.03)** | **-0.24 (0.03)** | **-0.23 (0.03)** | **-0.20 (0.03)** | **-0.24 (0.04)** |
|  | Hemispheric | **-0.09 (0.02)** | **-0.10 (0.03)** | **-0.09 (0.03)** | **-0.09 (0.03)** | **-0.10 (0.03)** | **-0.11 (0.03)** | **-0.10 (0.03)** | **-0.12 (0.04)** |
| **Curvature Index** | G_cingul.Post.ventral | **0.23 (0.02)** | **0.22 (0.02)** | **0.23 (0.03)** | **0.24 (0.03)** | **0.22 (0.02)** | **0.22 (0.03)** | **0.19 (0.03)** | 0.10 (0.04) |
|  | G_Ins_lg_and_S_cent_ins | 0.07 (0.02) | 0.07 (0.02) | 0.07 (0.03) | 0.07 (0.03) | **0.08 (0.02)** | **0.09 (0.03)** | 0.06 (0.03) | -0.01 (0.04) |
|  | G_postcentral | **-0.25 (0.03)** | **-0.25 (0.03)** | **-0.25 (0.03)** | **-0.25 (0.03)** | **-0.25 (0.03)** | **-0.22 (0.03)** | **-0.24 (0.03)** | **-0.3 (0.04)** |
|  | G_subcallosal | **-0.19 (0.02)** | **-0.19 (0.02)** | **-0.18 (0.03)** | **-0.19 (0.03)** | **-0.20 (0.02)** | **-0.19 (0.03)** | **-0.14 (0.03)** | **-0.15 (0.04)** |
|  | G_temp_sup.Plan_polar | **-0.16 (0.02)** | **-0.16 (0.02)** | **-0.17 (0.03)** | **-0.17 (0.03)** | **-0.16 (0.03)** | **-0.17 (0.03)** | **-0.11 (0.03)** | -0.10 (0.04) |
|  | S_circular_insula_ant | **-0.14 (0.02)** | **-0.14 (0.02)** | **-0.13 (0.03)** | **-0.16 (0.03)** | **-0.13 (0.03)** | **-0.14 (0.03)** | **-0.14 (0.03)** | -0.09 (0.04) |
|  | Hemispheric | **-0.12 (0.02)** | **-0.12 (0.02)** | **-0.14 (0.03)** | **-0.12 (0.03)** | **-0.12 (0.03)** | **-0.11 (0.03)** | **-0.09 (0.03)** | -0.09 (0.04) |

Note: **Bold** indicates associations that remained significant after false discovery rate (FDR) correction *(P\_FDR* < 0.05). The region names correspond to the Destrieux cortical atlas abbreviation

In leave-one-site-out sensitivity analyses, most regional associations remained significant after exclusion of each of the 17 sites (Figures S3-S19). In unilateral analyses, effect sizes were generally smaller than those observed for asymmetry. A significant association was observed between hallucination severity and right superior temporal sulcus Gaussian curvature (β = -0.26, SE = 0.03, FDR-*P* < 0.001), but not the corresponding left-sided measure. Detailed unilateral results for regions in which asymmetry was associated with hallucination severity provided in Table 2.

## Discussion

This large-scale mega-analysis identified the prominent and widespread associations between hallucination severity and Gaussian curvature (intrinsic curvature) asymmetry, with fewer associations in folding and curvature indices. For Gaussian curvature, although there was no significant association at the global level, several significant associations were observed in frontal regions, including the cingulate cortex, temporal regions, particularly superior and medial temporal areas, the insula, and the calcarine sulcus, as well as across the dorsal attention, auditory, default-mode, and somatosensory networks. Several findings were consistent with our a priori hypothesis of associations involving frontal, temporal, and insular regions and the auditory and default-mode networks; the associations involving the calcarine sulcus and dorsal attention and somatosensory networks were not anticipated. Most regional associations persisted after adjustment for additional demographic and clinical covariates, as well as age- and sex-interaction terms, indicating that these associations were robust to potential confounding and effect modification. Gaussian curvature asymmetry in the superior temporal sulcus and covarites explained the greatest proportion of variance in hallucination severity at the regional level (marginal R^2^ = 12.5%), while the multivariable model incorporating Gaussian curvature asymmetries across multimodal networks explained 10.9% of the variance (marginal R^2^ = 10.9%). Although the present findings did not fully test the original diagnosis-level formulation of the lateralization hypothesis of psychosis, the observation of hallucination-related asymmetry in regions previously implicated in schizophrenia, including the cingulate cortex, insula, and Sylvian fissure, provides anatomical convergence with this framework. Extending this framework beyond diagnostic differences, our findings suggest that cortical folding asymmetry varies dimensionally with hallucination severity across schizophrenia spectrum disorders. This regional and network-level convergence is consistent with a broader formulation in which altered cortical folding asymmetry is not necessarily a fixed diagnostic feature, but may represent a transdiagnostic, symptom-dimensional correlate of hallucinations.

Most significant associations were observed for Gaussian curvature (17 regions), with fewer associations involving the folding index (9 regions) and curvature index (6 regions), and none involving local gyrification index or mean curvature. A predominance of Gaussian curvature findings has also been reported in early-onset schizophrenia, with case-control differences in Gaussian curvature observed across several regions, including the right insular sulcus and left posterior cingulate region, alongside fewer abnormalities in folding and curvature indices (33). This may reflect the distinct information captured by Gaussain curvature, a direct measure of intrinsic curvature that has been proposed to index differential expansion underlying cortical folding and neurodevelopment (24, 25, 27, 31). Importantly, intrinsic curvature is only partially related to local gyrification index, surface area, and cortical thickness, suggesting that it captures complementary aspects of cortical morphology (28). This may explain why Gaussian curvature asymmetry showed the more widespread associations with hallucination severity than most extrinsic curvature measures in the present study and surface area or cortical thickness examined in previous ENIGMA studies (11). Lastly, the absence of significant global associations in Gaussian curvature is consistent with regional variation in differential expansion across the cortex (25), suggesting that hallucination-related alterations in cortical asymmetry may be regionally specific. Gaussian curvature may therefore provide complementary information about cortical morphology relevant to hallucination severity.

Particularly notable was the strong positive association in superior temporal sulcus asymmetry (β = 0.37), together with a significant unilateral association in the right (β = -0.26) but not the left superior temporal sulcus, suggesting smaller rightward asymmetry with higher hallucination severity. This finding shows anatomical convergence with previous studies using BrainVISA that reported altered superior temporal sulcus asymmetry in relation to hallucinations (16, 19, 21, 35). Conversely, the strongest negative association was observed in posterior lateral fissure asymmetry (β = -0.27), with a significant unilateral association in the right (β = 0.21) but not the left posterior lateral fissure, suggesting greater rightward asymmetry of the posterior Sylvian fissure with higher hallucination severity. This finding extended previously reported abnormalities of the Sylvian fissure in patients with schizophrenia and auditory hallucinations (14, 18). The association of the insula with hallucination severity further converges with previous meta-analytic evidence linking hallucinations to left insular volume (43, 44) and Gaussian curvature in right anterior insula (28). Hallucination severity was also associated with asymmetry in the superior frontal and middle-anterior cingulate regions, anatomically consistent with previous findings implicating the paracingulate sulcus in auditory hallucinations across schizophrenia and bipolar spectrum disorders (16, 17, 20, 21). Moreover, the correlation between Gaussian curvature asymmetry in the superior temporal sulcus and superior frontal region (r = 0.41) provides further regional dependency with previous work implicating the superior temporal and paracingulate sulci in hallucinations, although these associations were not consistently detected using different cortical folding measures (16, 35).

Beyond the expected auditory and medial frontal-cingulate regions, hallucination severity was also associated with Gaussian curvature asymmetry in the calcarine sulcus and inferior occipital cortex, extending the findings to visual regions. This is consistent with previous functional connectivity evidence linking auditory hallucinations to clusters involving the calcarine and lingual gyri (45), suggesting that hallucinations may involve distributed sensory systems beyond the auditory cortex. The significant correlation between Gaussian curvature asymmetry in the superior temporal sulcus and curvature index asymmetry in the postcentral gyrus (r = -0.33) indicates covariation in cortical folding asymmetry across auditory and somatosensory regions. At the network level, significant positive and negative associations were observed between hallucination severity and Gaussian curvature asymmetry in the auditory network, but negatively associated with asymmetry in the dorsal attention, default mode, and somatosensory networks. This pattern extends the regional findings by suggesting that hallucination-related cortical asymmetry is not only confined to auditory and default mode systems, but also involves networks supporting attentional control and somatosensory processing. Consistent with this interpretation, previous functional connectivity studies in schizophrenia have reported stronger connectivity between the default mode network and both auditory and somatosensory networks, alongside significantly weaker connectivity between the default mode and dorsal attention networks (46). Both default mode and dorsal attention networks have also been implicated in visual hallucinations (47). Altered interactions among these systems may relate to two complementary mechanisms of hallucinations: impaired reality monitoring, whereby internally generated experiences are misattributed to external sources (48-50), and sensory overload, potentially associated with lower structural and functional asymmetry in temporal regions (5, 51). These findings suggest that hallucination-related cortical folding asymmetry extends beyond auditory regions to distributed sensory and attentional systems.

This multi-site mega-analysis provides several refinements to the lateralization hypothesis of psychosis (1, 3, 52). First, there was no significant association between hallucination severity and global Gaussian curvature asymmetry, suggesting that hallucination-related alterations are regionally specific rather than expressed as a global brain abnormality. Second, associations were observed in lateral and medial temporal regions, the Sylvian fissure, superior frontal-middle cingulate regions encompassing the paracingulate sulcus, the posterior cingulate cortex, and the insula. Most significant associations remained robust after accounting for nonlinear age effects, age- and sex-related effect modification, antipsychotic dose, illness duration, education, and intelligence quotient. Third, associations extended beyond the expected auditory and default mode systems to visual and somatosensory systems, including the calcarine sulcus, inferior occipital cortex, and paracentral region. Consistent with these regional findings, multivariable network analyses implicated not only the auditory and default mode networks, but also the somatosensory and dorsal attention networks. Overall, these findings suggest that hallucination-related asymmetry extends across distributed sensory and attentional systems that may be relevant to impaired reality monitoring and sensory overload in hallucinations. Finally, these findings extend the lateralization hypothesis beyond a diagnosis-level formulation by suggesting that cortical folding asymmetry may represent a symptom-dimensional marker of hallucination severity across schizophrenia spectrum disorders.

Several limitations should be considered. First, this was a mega-analysis of cross-sectional retrospective data, and therefore the observed associations cannot establish causality. Second, hallucination modality was not consistently available across sites; consequently, the harmonized hallucination measure does not necessarily reflect a specific modality, although auditory hallucinations are the most common form of hallucination in schizophrenia spectrum disorders. Third, although the Destrieux atlas provides relatively fine-grained anatomical delineation, some regions combine gyri and sulci, which may limit the anatomical specificity of interpretation. Future studies should replicate this approach in bipolar spectrum disorders, given previous evidence of shared reduced leftward asymmetry of the paracingulate sulcus across schizophrenia and bipolar spectrum disorders (21). Such work could further test whether cortical asymmetry extends beyond a diagnosis-level framework towards a symptom-dimensional model of psychosis. Treatment response studies may also clarify whether cortical asymmetry is associated with treatment response in psychosis (6). Finally, given evidence of altered cortical asymmetry in autism spectrum disorders (53), applying a similar symptom-dimensional approach may help determine whether abnormalities of cortical lateralization represent a broader transdiagnostic feature.

In summary, this large-scale mega analysis of nearly 1,600 patients with schizophrenia spectrum disorders identified robust associations between hallucination severity and cortical folding asymmetry, with the most widespread findings observed for Gaussian curvature, a direct measure of intrinsic curvature relevant to the differential expansion hypothesis of cortical folding development. These associations extended beyond previously implicated frontotemporal regions, particularly the superior temporal and paracingulate sulci, to include medial temporal, posterior cingulate, calcarine and inferior occipital, and paracentral regions. At the network level, hallucination severity was associated with Gaussian curvature asymmetries in the auditory, default mode, dorsal attention, and somatosensory networks, supporting a distributed basis of hallucinations that extends beyond auditory processing to encompass systems involved in reality monitoring and sensory processing. Together, these findings extend Crow’s lateralization hypothesis beyond its original diagnosis-level formulation, suggesting that cortical folding asymmetry may represent a regional and symptom-level marker of hallucinations. Given the relative developmental stability of cortical folding, regional Gaussian curvature asymmetry may represent a candidate transdiagnostic vulnerability biomarker of hallucination severity, although longitudinal and cross-diagnostic studies are needed to establish its predictive and clinical utility for early identification and intervention.

## Data Availability

All data produced in the present study are available upon reasonable request to the authors, with the consent of each contributing site, via the ENIGMA Schizophrenia Working Group.

## Abbreviations

**Cortical regions of interest (ROIs)**

The ROI names corresponding to the Destrieux cortical atlas abbreviations are as follows:

G_and_S_occipital_inf: Inferior occipital gyrus and sulcus
G_and_S_paracentral: Paracentral gyrus and sulcus
G_and_S_cingul.Mid.Ant: Middle-anterior part of the cingulate gyrus and sulcus
G_cingul.Post.ventral: Ventral posterior part of the cingulate gyrus
G_front_middle: Middle frontal gyrus
G_front_sup: Superior frontal gyrus
G_Ins_lg_and_S_cent_ins: Long insular gyrus and central sulcus of the insula
G_insular_short: Short insular gyri
G_oc.temp_med.Parahip: Medial occipito-temporal gyrus (parahippocampal part)
G_postcentral: Postcentral gyrus
G_rectus: Straight gyrus (gyrus rectus)
G_subcallosal: Subcallosal gyrus
G_temp_sup.Plan_polar: Planum polare of the superior temporal gyrus
G_temporal_inf: Inferior temporal gyrus
Lat_Fis.post: Posterior ramus of the lateral fissure (or lateral sulcus)
S_calcarine: Calcarine sulcus
S_circular_insula_ant: Anterior segment of the circular sulcus of the insula
S_circular_insula_sup: Superior segment of the circular sulcus of the insula
S_orbital_med.olfact: Medial orbital sulcus (olfactory sulcus)
S_temporal_sup: Superior temporal sulcus
S_temporal_transverse: Transverse temporal sulcus

## Cortical multimodal networks

The multimodal networks defined by the HCP-MMP1 atlas are as follows:

Auditory network: A1, PSL, STV, OP4, OP1, OP2-3, 52, RI, TA2, STGa, PBelt, A5, STSda, STSdp, STSvp, TPOJ1, Ig, MBelt, LBelt, A4, STSva

Default mode network: RSC, SFL, PCV, 7m, POS1, 23d, v23ab, d23ab, 31pv, a24, d32, p32, 10r, 47m, 8Av, 8Ad, 9m, 8BL, 9p, 10d, 45, 47l, 9a, 47s, s6-8, Pir, PreS, H, TE1a, TE2a, PGi, PGs, 31pd, 31a, s32, p10p, TE1m, p24

Dorsal attention network: PEF, 7AL, 7Am, 7PL, 7PC, LIPv, VIP, MIP, IFJp, LIPd, 6a, PFt, AIP, TE2p, PHT, TPOJ2, TPOJ3, PGp, IP0

Frontoparietal network: 55b, POS2, 7Pm, 8BM, 8C, 44, a47r, IFJa, IFSp, IFSa, p9-46v, a9-46v, a10p, 11l, i6-8, TE1p, IP2, IP1, PFm, p47r

Limbic network: 10v, 10pp, 13l, OFC, EC, PeEc, TGd, TF, 25, pOFC, TGv, PI

Salience network: FEF, 5mv, 23c, SCEF, 6ma, p24pr, 33pr, a24pr, p32pr, 6r, 46, 9-46d, 43, PFcm, PoI2, FOP4, MI, AVI, AAIC, FOP1, FOP3, FOP2, PFop, PF, PoI1, FOP5, a32pr

Somatosensory network: 4, 3b, 5m, 5L, 24dd, 24dv, 1, 2, 3a, 6d, 6mp, 6v

Visual network: V1, MST, V6, V2, V3, V4, V8, V3A, V7, IPS1, FFC, V3B, LO1, LO2, PIT,MT, ProS, PHA1, PHA3, PH, DVT, V6A, VMV1, VMV3, PHA2, V4t, FST, V3CD,LO3,VMV2, VVC

