## Supplementary Materials for "Mega-analysis of cortical folding asymmetries associated with hallucinations in schizophrenia spectrum disorder via the ENIGMA consortium"

**Supplementary Methods**

Constituent regions of the HCP-MMP1 multimodal networks

Cortical folding metrics

Analyses variables and formulae

**Supplementary Results**

Table S1. Demographics and clinical information (datasets)

Table S2. Dataset-specific information

Figure S1. Map of contributing sites

Figure S2. Site-wise distributions before and after harmonization of left and right Gaussian curvature using the combat.enigma package

Figures S3-19. Sensitivity analyses excluding the 1/17 cohort (leave-one-site-out analyses)

### Supplement Methods

**Constituent regions of the HCP-MMP1 multimodal networks**

The constituent regions of each multimodal network in the HCP-MMP1 atlas were as follows:

Auditory network: A1, PSL, STV, OP4, OP1, OP2-3, 52, RI, TA2, STGa, PBelt, A5, STSda, STSdp, STSvp, TPOJ1, Ig, MBelt, LBelt, A4, STSva.

Default mode network: RSC, SFL, PCV, 7m, POS1, 23d, v23ab, d23ab, 31pv, a24, d32, p32, 10r, 47m, 8Av, 8Ad, 9m, 8BL, 9p, 10d, 45, 47l, 9a, 47s, s6-8, Pir, PreS, H, TE1a, TE2a, PGi, PGs, 31pd, 31a, s32, p10p, TE1m, p24.

Dorsal attention network: PEF, 7AL, 7Am, 7PL, 7PC, LIPv, VIP, MIP, IFJp, LIPd, 6a, PFt, AIP, TE2p, PHT, TPOJ2, TPOJ3, PGp, IP0.

Frontoparietal network: 55b, POS2, 7Pm, 8BM, 8C, 44, a47r, IFJa, IFSp, IFSa, p9-46v, a9-46v, a10p, 11l, i6-8, TE1p, IP2, IP1, PFm, p47r. Limbic network: 10v, 10pp, 13l, OFC, EC, PeEc, TGd, TF, 25, pOFC, TGv, PI.

Salience network: FEF, 5mv, 23c, SCEF, 6ma, p24pr, 33pr, a24pr, p32pr, 6r, 46, 9-46d, 43, PFcm, PoI2, FOP4, MI, AVI, AAIC, FOP1, FOP3, FOP2, PFop, PF, PoI1, FOP5, a32pr.

Somatosensory network: 4, 3b, 5m, 5L, 24dd, 24dv, 1, 2, 3a, 6d, 6mp, 6v.

Visual network: V1, MST, V6, V2, V3, V4, V8, V3A, V7, IPS1, FFC, V3B, LO1, LO2, PIT, MT, ProS, PHA1, PHA3, PH, DVT, V6A, VMV1, VMV3, PHA2, V4t, FST, V3CD, LO3, VMV2, VVC.

**Cortical folding metrics**

Principal curvatures (*K_max_*, *K_min_*): maximal or minimal curvature of the cortical surface at each vertex.

*Area_pial* : pial surface area of each region.

*Area_outer* : corresponding smoothed outer surface area of each region.

**Mean curvature (meancurv)** = $\frac{Kmax + Kmin}{2}$

**Gaussian curvature (gauscurv)** = $Kmax * Kmin$

**Folding index (foldind)** = $\frac{1}{4\pi}\iint|Kmax|(|Kmax|-|Kmin|) dArea\_pial$

**Curvature index (curvind)** = $\frac{1}{4\pi}\iint(Kmax *Kmin) dArea\_pial$ if 𝐾𝑚𝑎𝑥 ∗𝐾𝑚𝑖𝑛 > 0, otherwise = 0

**Local gyrification index (pial_lgi)** = $\frac{Area\_pial}{Area\_outer}$

**Analyses variables and formulae**

**Asymmetry index (AI)**: continuous variable, ranging from -2 to 2.

**Hallucinations severity score (H)**: continuous variable, ranging from 1 to 7 after harmonization.

**Sex**: binary variable.

**Age**: continuous variable.

**Estimated intracranial volume (eTIV)**: continuous variable.

**Modified z-score of average bilateral Euler numbers (mZ_Euler)**: continuous variable.

**Site**: categorical variable, included as a random effect.

**Age²**: quadratic age term.

**Antipsychotic dose (AP)**: antipsychotic dose expressed in chlorpromazine equivalents.

**Duration of illness (illness_yr)**: duration of illness in years.

**Education (education)**: years of education.

**Global Assessment of Functioning (GAF)**: functional score.

**Intelligence quotient (IQ)**: assessed using the Wechsler Adult Intelligence Scale.

**Modified z-score of left Euler numbers (mZ_Euler_lh)**: continuous variable.

**Modified z-score of right Euler numbers (mZ_Euler_rh)**: continuous variable.

**Primary analyses:**

1. **Regional analyses.** Associations between hallucination severity and regional asymmetry indices were tested using linear mixed-effects models:

H ~ Destrieux regional AI + Age + Sex + eTIV + mZ_Euler + (1|Site)

2. **Correlations among regional asymmetry indices**. Mixed-effects Pearson correlations were calculated between pairs of regional asymmetry indices, adjusting for sex, age, eTIV, and mZ_Euler, with site included as a random effect:

ρ(AI Destrieux region A)(AI Destrieux region B)·{Sex, Age, eTIV , mZ_Euler, (1|Site)}

3. **Multimodal network analyses.** Associations between hallucination severity and network-level asymmetry indices were tested using a multivariable linear mixed-effects model including the eight HCP-MMP1 multimodal networks:

H ~ Auditory network AI + Default mode AI + Dorsal attention AI + Frontoparietal AI + Limbic AI + Salience AI + Somatosensory AI + Visual AI + Age + Sex + eTIV + mZ_Euler + (1|Site)

**Secondary analyses:**

Secondary analyses repeated the regional mixed-effects models for metrics showing significant associations in the primary analyses, incorporating additional covariates or interaction terms:

(1) Quadratic age: H ~ Destrieux regional AI + Age + Age^2^ + Sex + eTIV + mZ_Euler + (1|Site)
(2) AI-by-age interaction: H ~ Destrieux regional AI * Age + Sex + eTIV + mZ_Euler + (1|Site)
(3) AI-by-sex interaction: H ~ Destrieux regional AI * Sex + Age + eTIV + mZ_Euler + (1|Site)
(4) Antipsychotic dose: H ~ Destrieux regional AI + Age + Sex + eTIV + mZ_Euler + AP + (1|Site)
(5) Duration of illness: H ~ Destrieux regional AI + Age + Sex + eTIV + mZ_Euler + illness_yr + (1|Site)
(6) Education: H ~ Destrieux regional AI + Age + Sex + eTIV + mZ_Euler + education + (1|Site)
(7) GAF: H ~ Destrieux regional AI + Age + Sex + eTIV + mZ_Euler + GAF + (1|Site)
(8) IQ: H ~ Destrieux regional AI + Age + Sex + eTIV + mZ_Euler + IQ + (1|Site)

**Sensitivity analyses:**

1. **Leave-one-site-out analysis.** Regional mixed-effects models for metrics showing significant associations in the primary analyses were repeated after sequentially excluding each of the 17 sites to assess the robustness of the findings to individual-site contributions.
2. **Unilateral regional analysis.** Regional mixed-effects models were repeated using the corresponding left- or right-hemisphere metric instead of the regional AI for regions showing significant associations in the primary analyses, to assess whether the observed associations were driven by unilateral changes:
(1) H ~ Destrieux regional left metric + Age + Sex + eTIV + mZ_Euler_lh + (1|Site)
(2) H ~ Destrieux regional right metric + Age + Sex + eTIV + mZ_Euler_rh + (1|Site)

### Supplement Results

**Table S1. Demographics and clinical Information (datasets)**

| **Demographic and clinical profiles** | | | | | | | | | | | | | |
| --- | --- | --- | --- | --- | --- | --- | --- | --- | --- | --- | --- | --- | --- |
| **Dataset** | **Country** | **Sample size (N)** | **Age**  **(mean,**  **SD)** | **Male (N, %)** | **Hallucination severity scores* (median, IQR)** | **Raw score** | | | **Antipsychotic dose (chlorpromazine equivalent; mean, SD)** | **Duration of illness (years; mean, SD)** | **Years of education (mean, SD)** | **GAF (median, IQR)** | **IQ**  **(median, IQR)** |
|  |  |  |  |  |  | **PANSS P3**  **(median, IQR)** | **SAPS GH**  **(median, IQR)** | **BPRS Hallucination**  **(median, IQR)** |  |  |  |  |  |
| **CIAM** | South Africa | 23 | 30.7 (6.5) | 15 (65.2%) | 1 (1.5) | 1 (1.5) | NA | NA | 853.2  (1919.4) | 7.6 (6.8) | NA | 60 (7.8) | NA |
| **COBRE** | United States | 59 | 36 (13.4) | 47 (65.2%) | 3 (3) | 3 (3) | NA | NA | 585.7  (1219.7) | 14.7 (12.7) | 12.4 (1.8) | 42 (10.5) | 99 (29) |
| **FIDMAG** | Spain | 105 | 38.4 (11.2) | 81 (77.1%) | 2 (3) | 2 (3) | NA | NA | 606  (519) | 15.2 (11.6) | 11.4 (3.9) | 51 (20) | 88 (23) |
| **Geneva** | Switzerland | 50 | 37.5 (10.2) | 40 (80%) | 1 (0) | 1 (0) | NA | NA | NA | 24.7 (6.7) | NA | NA | NA |
| **IGP** | Australia | 68 | 41.7 (11.1) | 40 (58.8%) | 1 (2) | 1 (2) | NA | NA | 655.2  (1119.7) | 18.8 (9.5) | 14.2 (2.5) | 51 (18.5) | 107 (20) |
| **Marburg** | Germany | 130 | 38.8 (11.9) | 71 (54.6%) | 1.2 (0.9) | NA | 0 (1) | NA | 427.4  (592.2) | 16.4 (11.4) | 11.7 (2.5) | 51 (19) | 107 (24) |
| **Münster** | Germany | 40 | 36.2 (11.6) | 19 (47.5%) | 1.2 (2.6) | NA | 0 (3) | NA | 538.7  (657.7 | 13.7 (9.3) | 13.2 (2.6) | 54 (19) | 107 (18) |
| **NU** | United States | 108 | 34.2 (12.9) | 74 (68.5%) | 1.2 (2.6) | NA | 0 (3) | NA | 681.8  (692.8) | 12.1 (12.4) | NA | NA | 89.5 (25.6) |
| **OLIN** | United States | 69 | 41 (13.3) | 42 (60.9%) | 4 (4) | NA | NA | 4 (4) | 328.4  (521.6) | 16.2 (13.1) | 3.2 (1.1) | 60 (10) | 88 (21) |
| **PAFIP** | Spain | 239 | 30.2 (8.7) | 142 (59.4%) | 1.2 (4.3) | NA | 0 (5) | NA | 197.7  (83.7) | 0.8 (1.1) | 10.5 (3.4) | 60 (65) | NA |
| **RomeSL** | Italy | 157 | 39.4 (11.5) | 104 (66.2%) | 3 (3) | 3 (3) | NA | NA | 496.5  (643.3) | 14.7 (10.7) | 12.1 (3.2) | 41 (18) | NA |
| **SCORE** | Germany | 63 | 27.1 (7.3) | 45 (71.4%) | 2 (2) | NA | NA | 2 (2) | 113  (242.2) | 1.3 (1.6) | 13.4 (3.1) | 56 (11) | 104 (22) |
| **Singapore** | Singapore | 178 | 33.2 (9.4) | 120 (67.4%) | 1 (2) | 1 (2) | NA | NA | 208.1  (181.7) | 7.5 (8) | 11.8 (2.3) | 43 (31) | NA |
| **SWIFT** | Germany | 23 | 34.6 (11) | 16 (69.6%) | 1 (2) | 1 (2) | NA | NA | 555.4  (276.9) | 9.7 (8) | NA | NA | NA |
| **TOP** | Norway | 194 | 31.1 (9.1) | 115 (59.2%) | 3 (3) | 3 (3) | NA | NA | 367.4  (351.2) | 7.7 (7.3) | 13.1 (2.8) | 40.5 (10.8) | NA |
| **UCISZ** | United States | 26 | 42.9 (10.8) | 21 (80.8%) | 3 (3) | 3 (3) | NA | NA | 523.7  (447.8) | 17.3 (10.2) | 13.1 (2.3) | NA | NA |
| **Zürich** | Switzerland | 60 | 30.5 (8.5) | 45 (75%) | 1 (2) | 1 (2) | NA | NA | 494.8  (456.7) | 8.4 (7.3) | 11.7 (2.6) | NA | NA |

N = number; SD = standard deviation; IQR = interquartile range; PANSS P3 = Positive and Negative Syndrome Scale Hallucinatory Behavior item (raw score); SAPS GH = Scale for the Assessment of Positive Symptom Global Rating of Hallucinations (raw score); BPRS Hallucination = Brief Psychiatric Rating Scale Hallucinatory Behavior item (raw score); IQ = intelligence quotient; GAF = Global Assessment of Functioning. *Hallucination severity scores were derived from the PANSS P3, SAPS GH, or BPRS Hallucinatory Behavior item and harmonized to a 1-7 scale.

**Table S2. Dataset-specific information**

| **Dataset-specific information** | | | | | | |
| --- | --- | --- | --- | --- | --- | --- |
| **Dataset** | **Instrument for diagnosis** | **Number of**  **scanners** | **Scanner manufacturer and type** | **Imaging protocols** | **Slice orientation** | **FreeSurfer version** |
| **CIAM** | Structured Clinical Interview for DSM-IV Axis I Disorders (SCID) | 1 | Siemens 3.0 T Allegra | Magnetization prepared rapid acquisition gradient (MPRGE) sequence, 160 slices, TR=2300 ms, TE=3.93 ms, TI=1100 ms, resolution 1.3×1×1 mm3, 256 mm FOV | Sagittal | 7.4.1 |
| **COBRE** | SCID using DSM-IV | 1 | Siemens 3.0 T TIM Trio | 5-echo multi-echo MPRAGE sequence [TE (echo times) = 1.64, 3.5, 5.36, 7.22, 9.08 ms, TR (repetition time) = 2.53 s, TI (inversion time) = 1.2 s, 7° flip angle, number of excitations (NEX) = 1, slice thickness = 1 mm, FOV (field of view) = 256 mm, resolution = 256x256 | Sagittal | 7.4.1 |
| **FIDMAG** | SCID using DSM-IV | 1 | GE 1.5 T Signa | A gradient echo echo-planar imaging (EPI) sequence was used. Each volume contained 16 axial planes acquired with the following parameters: TR = 2000 ms, TE = 40 ms, flsc angle = 70×, section thickness = 7 mm, section skip = 0.7 mm, in-plane re-solution = 3r3 mm. | Axial | 7.1.1 |
| **Geneva** | DSM-IV | 1 | Siemens 3.0 T Magnetom Prisma | MPRAGE sequence in 208 sagittal-plane slices of 256 mm × 256 mm with a 1 mm × 1 mm resolution and a slice thickness of 1 mm | Sagittal | 7.4.0 |
| **IGP** | Mini-International  Neuropsychiatric Interview (MINI) for ICD-10 | 1 | Philips 3.0 T Achieva TX | MPRAGE; TR 8.9ms, TE 4.1ms, . Flip angle: 8 degrees, FOV 240mm, matrix 268 x 268, 200 sagittal slices, slice thickness 0.9mm (no gap) | Sagittal | 5.3 for pre-processing and 7.3 for metrics extraction |
| **Marburg** | SCID-I using DSM-IV-TR | 1 | Siemens 3.0 T TIM Trio  Syng | MPRAGE imaging sequence. 1 acquisition. Flip angle: 9 degrees. TE: 2.26 ms. TR: 1900 ms. TI: 900 ms. Acceleration factor: 2Field of view: 256. Image dimensions: 256x256x176 voxels. Voxel size: 1x1x1 mm. | Sagittal | 8-beta for pre-processing and 7.4.1 for metrics extraction |
| **Münster** | SCID-I using DSM-IV-TR | 1 | Siemens 3.0 T Prisma | MPRAGE imaging sequence. 1 acquisition. Flip angle: 8 degrees. TE: 2.28 ms. TR: 2130 ms. TI: 900 ms. Acceleration factor: 2. Field of view: 256. Image dimensions: 256x256x192 voxels. Voxel size: 1.0x1.0x1.0mm. | Sagittal | 8-beta for pre-processing and 7.4.1 for metrics extraction |
| **NU** | SCID using DSM-IV | 1 | Siemens 1.5 T Vision | MPRAGE sequence (TR = 10 ms,TE = 4 ms, flip angle = 30° ACQ-1, Matrix = 256 × 256, scanningtime = 5.6 min) with 1 mm × 1 mm × 1.25 mm isotropic resolution. | Sagittal | 7.3.2 |
| **OLIN** | SCID | 1 | Siemens 3.0 T Skyra | MPRAGE sequence (TR/TE/TI=2200/4.13/766 ms, flip angle=13°, voxel size [isotropic]=0.8mm, image size=240 x 320 x 208 voxels), with axial slices parallel to the AC-PC line. | Axial | 7.3.2 |
| **PAFIP** | SCID-I using DSM-IV-TR | 2 | GE 1.5 T Signa;  Philips 3.0 T Achieva | GE 1.5 T Signa : Spoiled grass (SPGR) sequence. TE = 5 ms, TR =24 ms, NEX = 2, rotation angle = 45°, FOV = 26×19.5 cm, slice thickness = 1.5 mm, and a matrix of 256×192; whereas for 3 T were: TE = 3.7 ms, TR = 8.2 ms, flip angle = 8°, acquisition matrix = 256×256, voxel size = 0.94×0.94×1 mm and 160 contiguous slices. Philips 3.0 T Achieva: TE = 3.7 ms, TR = 8.2 ms, flip angle = 8°, acquisition matrix = 256×256, voxel size = 0.94×0.94×1 mm and 160 contiguous slices. | Coronal | 7.4.1 |
| **RomeSL** | SCID-I/P using DSM-IV-TR | 1 | Siemens 3.0 T Allegra | MPRAGE: TE/TR = 2.4/7.92 ms, flip angle=15°, voxel size 1×1×1 mm, slices 176, matrix 256x256 | Sagittal | 6.0.0 for pre-processing and 7.1.1 for metrics extraction |
| **SCORE** | DSM-IV | 1 | Siemens 3.0 T Magnetom Verio | MPRAGE sequence was acquired using TR/TE/flip angle: 2000 ms/3.4 ms/8°; 160 slices covering the whole brain; FoV: 176 mm; matrix size: 256×256; voxel size: 1×1×1mm3. | Sagittal | 7.4.1 |
| **Singapore** | DSM-IV | 1 | Philips 3.0 T | MPRAGE. Acquisition parameters were: echo time (TE) = 3.8ms, repetition time (TR) = 8.4ms, inversion time (TI) = 3000ms, flip angle = 8 degrees, voxel size = 1 x 1 x 1 mm^3, field of view (FOV) = 240mm^2, and acquisition matrix = 256 x 204. | Axial | 7.4.1 |
| **SWIFT** | SCID using DSM-IV | 1 | Siemens 3.0 T Magnetom Verio | MPRAGE. The 160 sagittal slices of 1.0 mm thickness, 256 x 256 mm2 field of view (FOV), and a matrix size 256 x 256 had a voxel size of 1 x 1 x 1 mm3 . Further scan parameters were 2.30 ms repetition time (TR), 2.98 ms echo time (TE), and 900 ms inversion time (TI). | Sagittal | 7.4.1 |
| **TOP** | SCID using DSM-IV | 1 | Siemens 1.5T Magnetom Sonata | MPRAGE (TE = 3.93 ms, TR = 2730 ms, TI = 1000 ms, flip angle = 7°; FOV = 24 cm, voxel size= 1.33 x 0.94 x 1 mm3, number of partitions = 160 | Sagittal | 6.0.0 for pre-processing and 7.4.1 for metrics extraction |
| **UCISZ** | SCID-I/P using DSM-IV-TR | 1 | Philips 3.0 T Achieva | T1TFE:200 sagittal slices, 320x274 matrix size, .75mm isotropic, TR = 11ms, TE =4.562ms, flip angle = 18° | Sagittal | 7.2.0 for pre-processing and 7.4.1 for metrics extraction |
| **Zürich** | MINI for DSM-IV. | 1 | Philips 3.0 T | ultra-fast gradient echo T1-weighted sequence(TR=8.4ms, TE=3.8ms, flip angle=8°) in 160 sagittal plan slices (1mm slice thickness, no slice gap) of 240×240mm2 resulting in 1x1x1mm3voxels | Sagittal | 6.0.0 for pre-processing and 7.4.0 for metrics extraction |

**Figure S1**

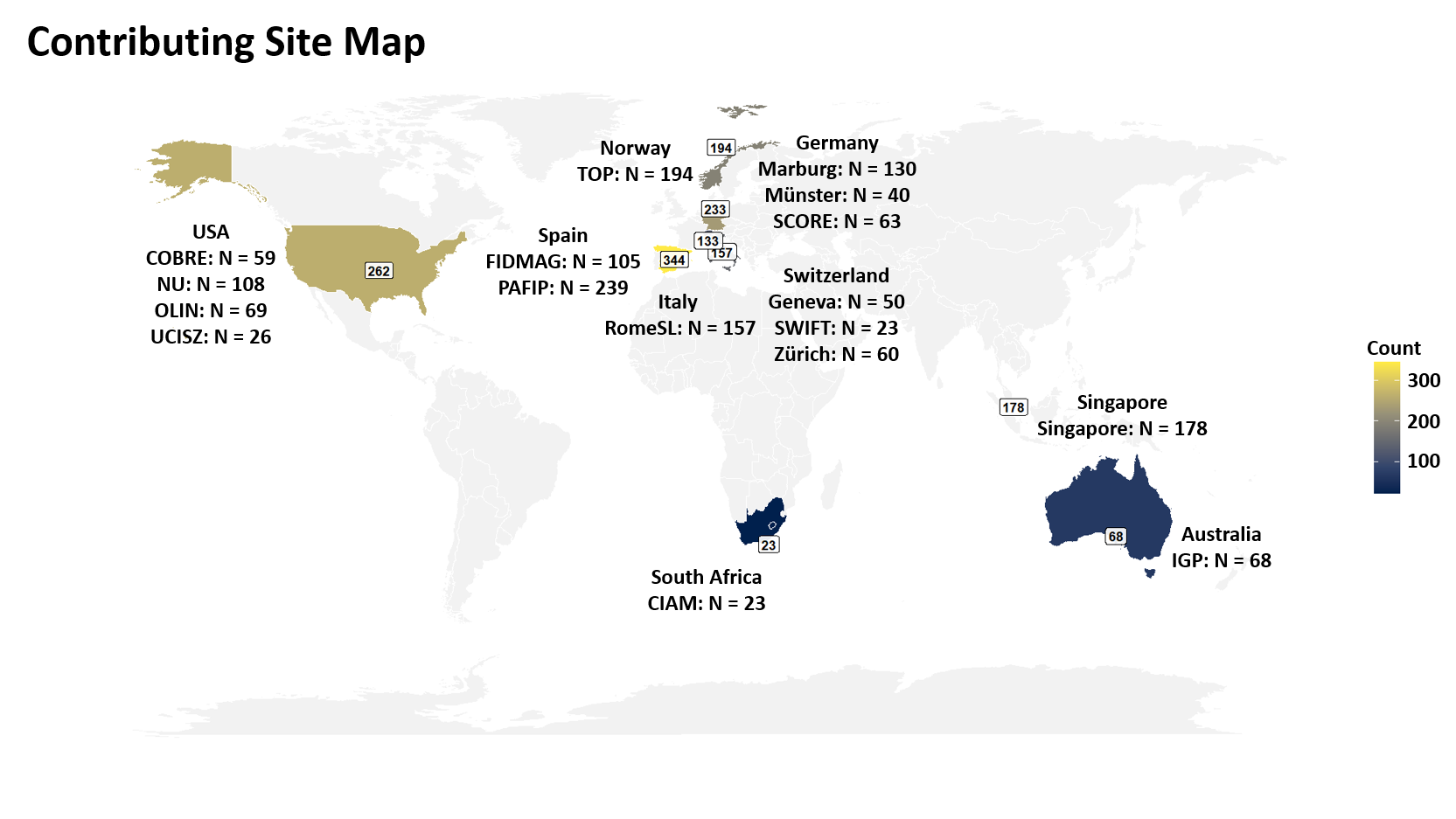

**Figure S1. Map of contributing sites.** Numbers in each country indicate the total number of patients included in the study. The color scale from blue to yellow represents the number of patients.

**Figure S2**

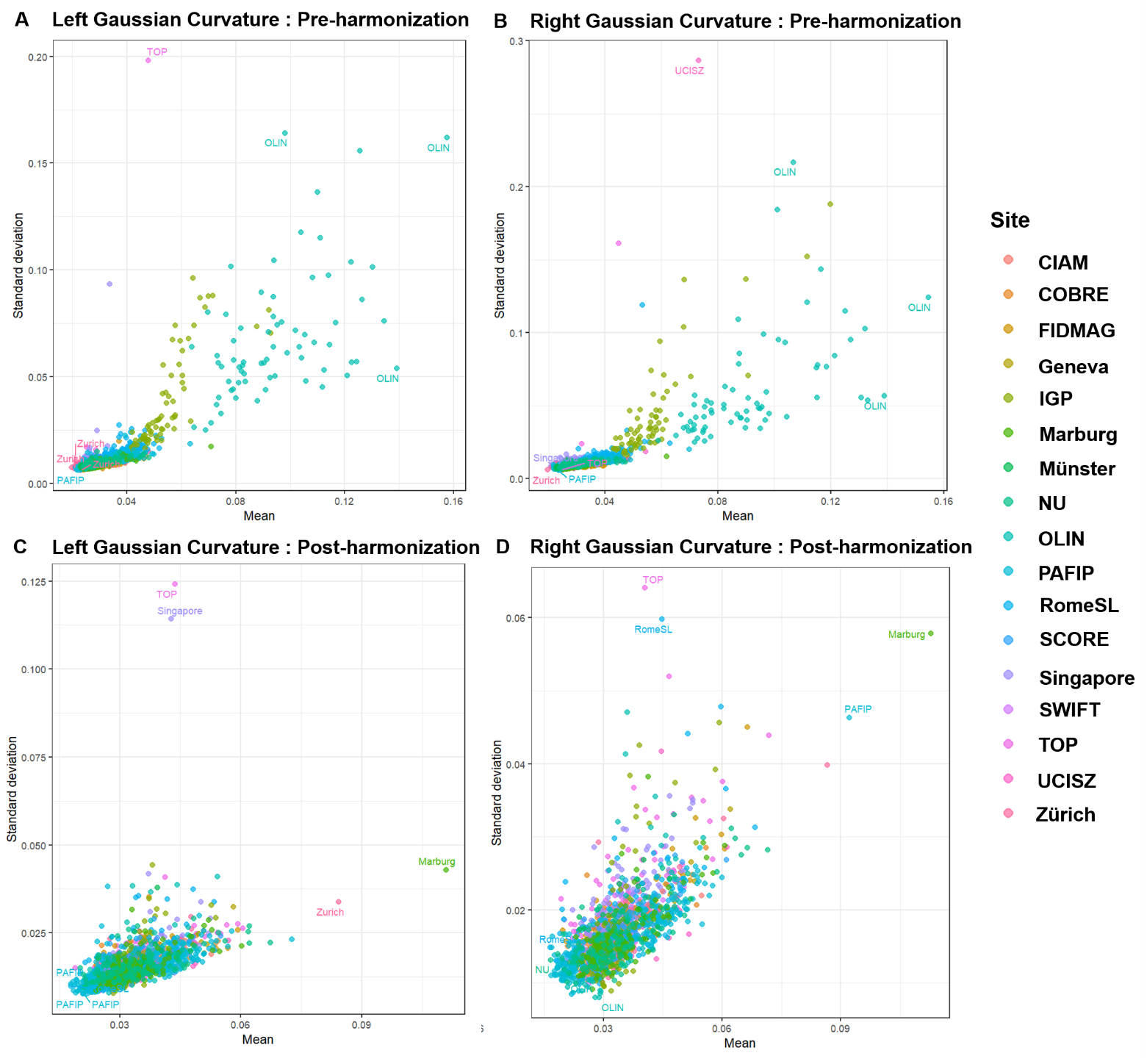

**Figure S2. Site-wise distributions before and after harmonization of left and right Gaussian curvature using the combat.enigma package.** Panels A and C show left-hemisphere Gaussian curvature, and panels B and D show right-hemisphere Gaussian curvature. Top panels (A and B) show values before harmonization, and bottom panels (C and D) show values after harmonization. Harmonization reduces site-related dispersion while preserving variability associated with sex, age, and hallucination scores. Each dot represents an individual patient’s values across all regions of the Destrieux atlas. Colors indicate contributing sites.

**Figure S3**

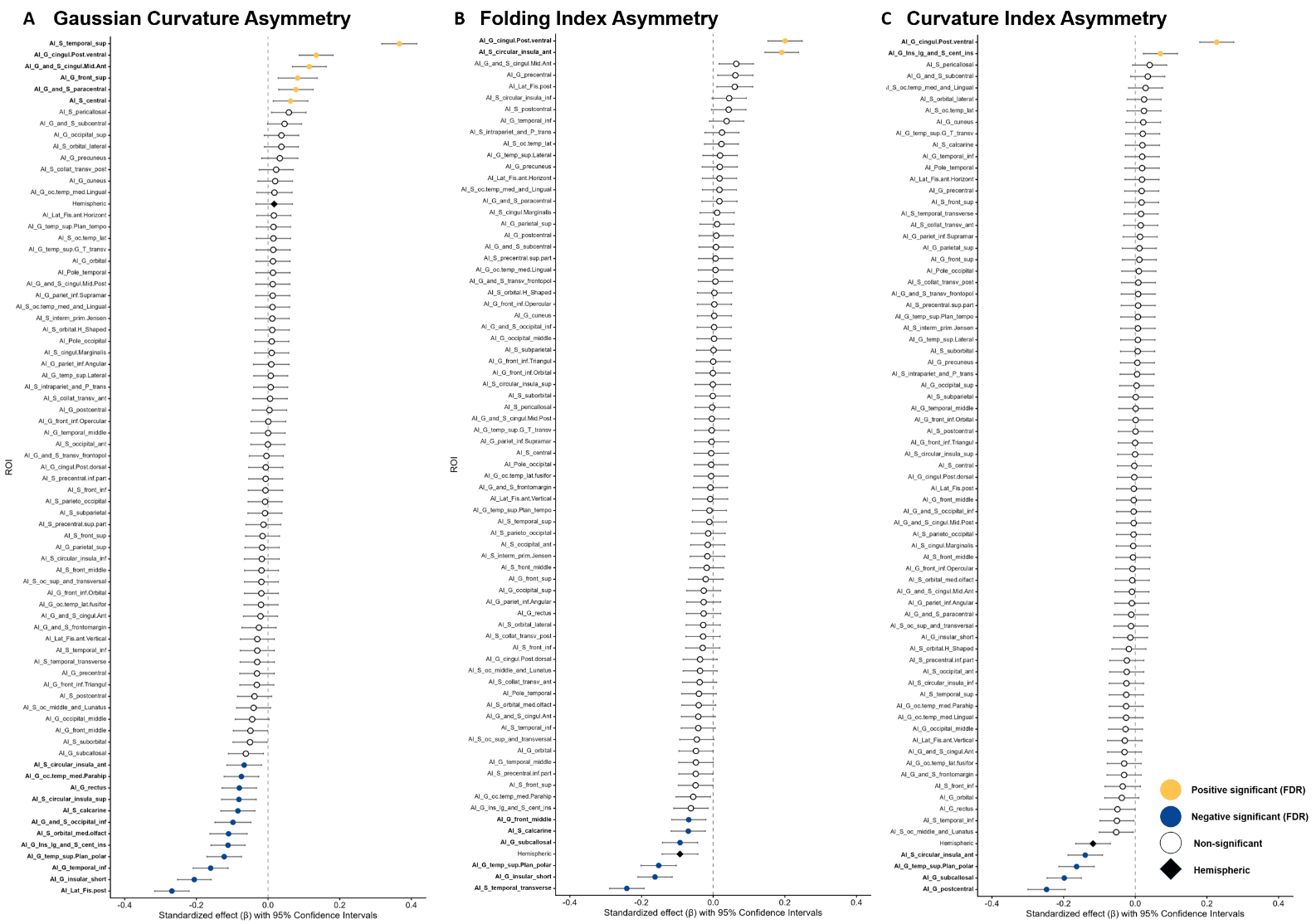

**Figure S3. Sensitivity analysis excluding the CIAM cohort (leave-one-site-out analysis).** Associations between hallucinations and asymmetry indices of Gaussian curvature (A), folding index (B), and curvature index (C). Orange circles indicate regions with positive associations that survived false discovery rate (FDR) correction (*P*_FDR < 0.05), blue circles indicate regions with negative associations that survived FDR correction, and white circles indicate non-significant regions. Black diamonds denote hemispheric asymmetry indices. All results are presented as standardized regression coefficients (β) with 95% confidence intervals. Region of interest (ROI) names correspond to the Destrieux cortical atlas abbreviations.

**Figure S4**

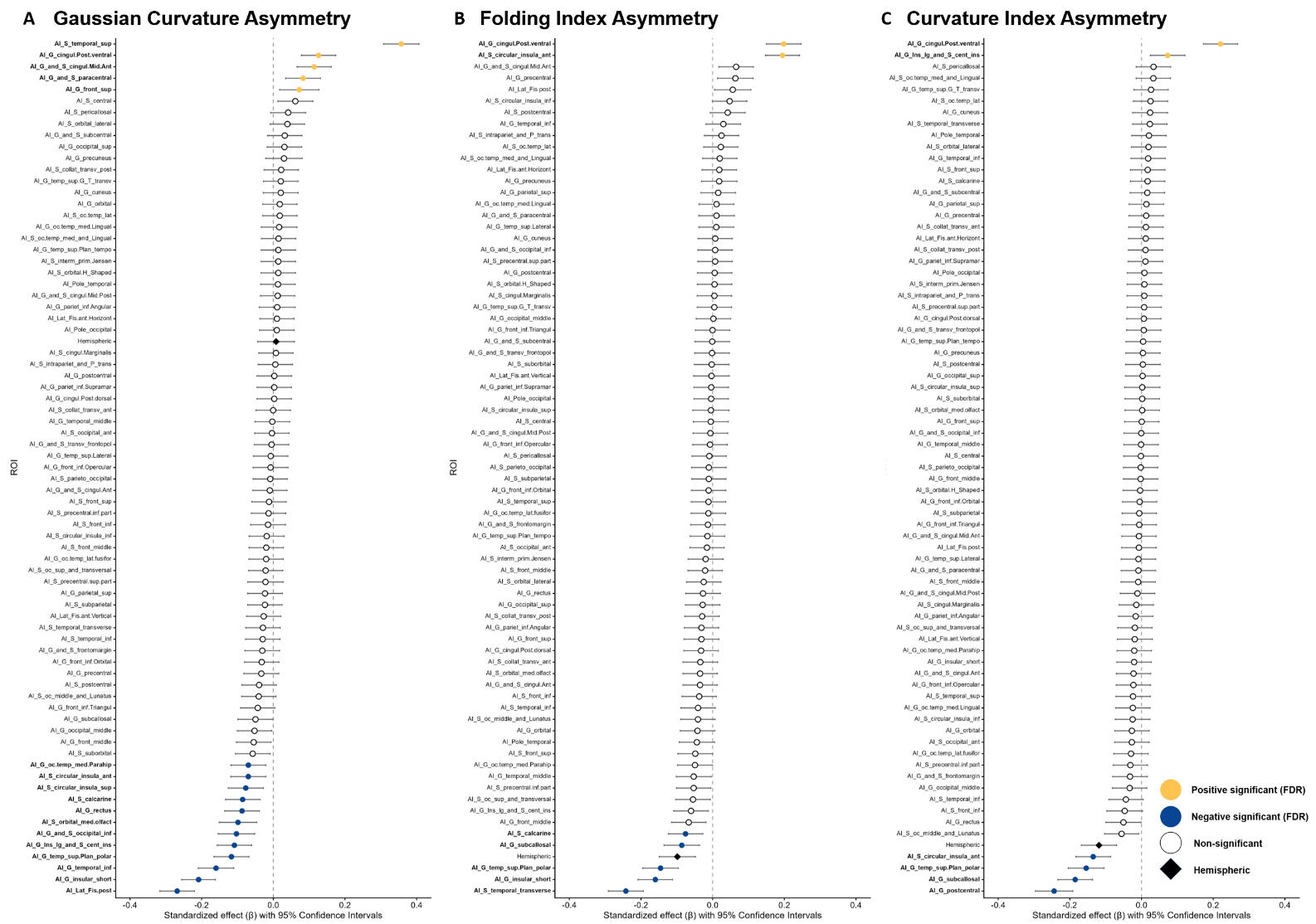

**Figure S4. Sensitivity analysis excluding the COBRE cohort (leave-one-site-out analysis).** Associations between hallucinations and asymmetry indices of Gaussian curvature (A), folding index (B), and curvature index (C). Orange circles indicate regions with positive associations that survived false discovery rate (FDR) correction (*P*_FDR < 0.05), blue circles indicate regions with negative associations that survived FDR correction, and white circles indicate non-significant regions. Black diamonds denote hemispheric asymmetry indices. All results are presented as standardized regression coefficients (β) with 95% confidence intervals. Region of interest (ROI) names correspond to the Destrieux cortical atlas abbreviations.

**Figure S5**

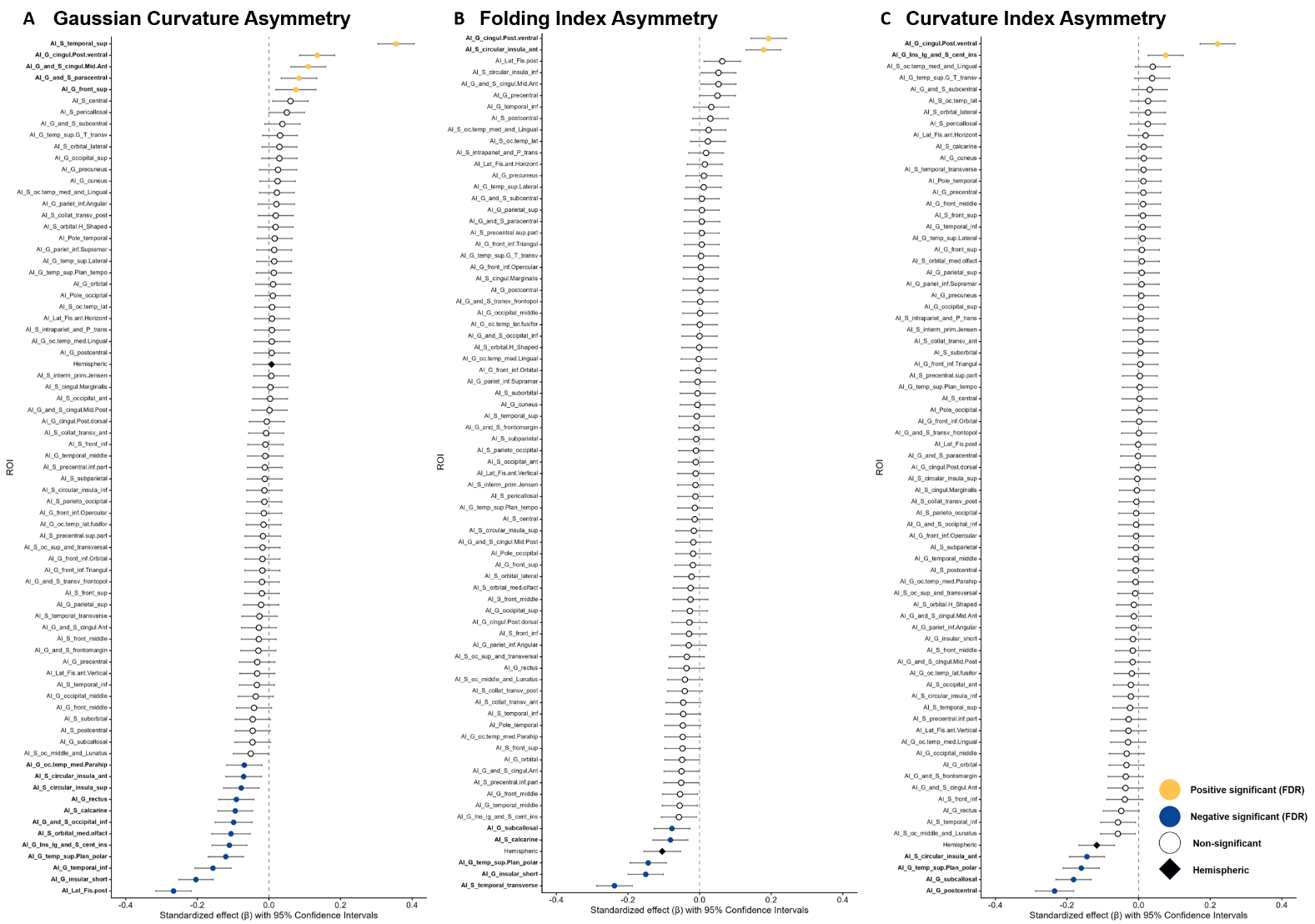

**Figure S5. Sensitivity analysis excluding the FIDMAG cohort (leave-one-site-out analysis).** Associations between hallucinations and asymmetry indices of Gaussian curvature (A), folding index (B), and curvature index (C). Orange circles indicate regions with positive associations that survived false discovery rate (FDR) correction (*P*_FDR < 0.05), blue circles indicate regions with negative associations that survived FDR correction, and white circles indicate non-significant regions. Black diamonds denote hemispheric asymmetry indices. All results are presented as standardized regression coefficients (β) with 95% confidence intervals. Region of interest (ROI) names correspond to the Destrieux cortical atlas abbreviations.

**Figure S6**

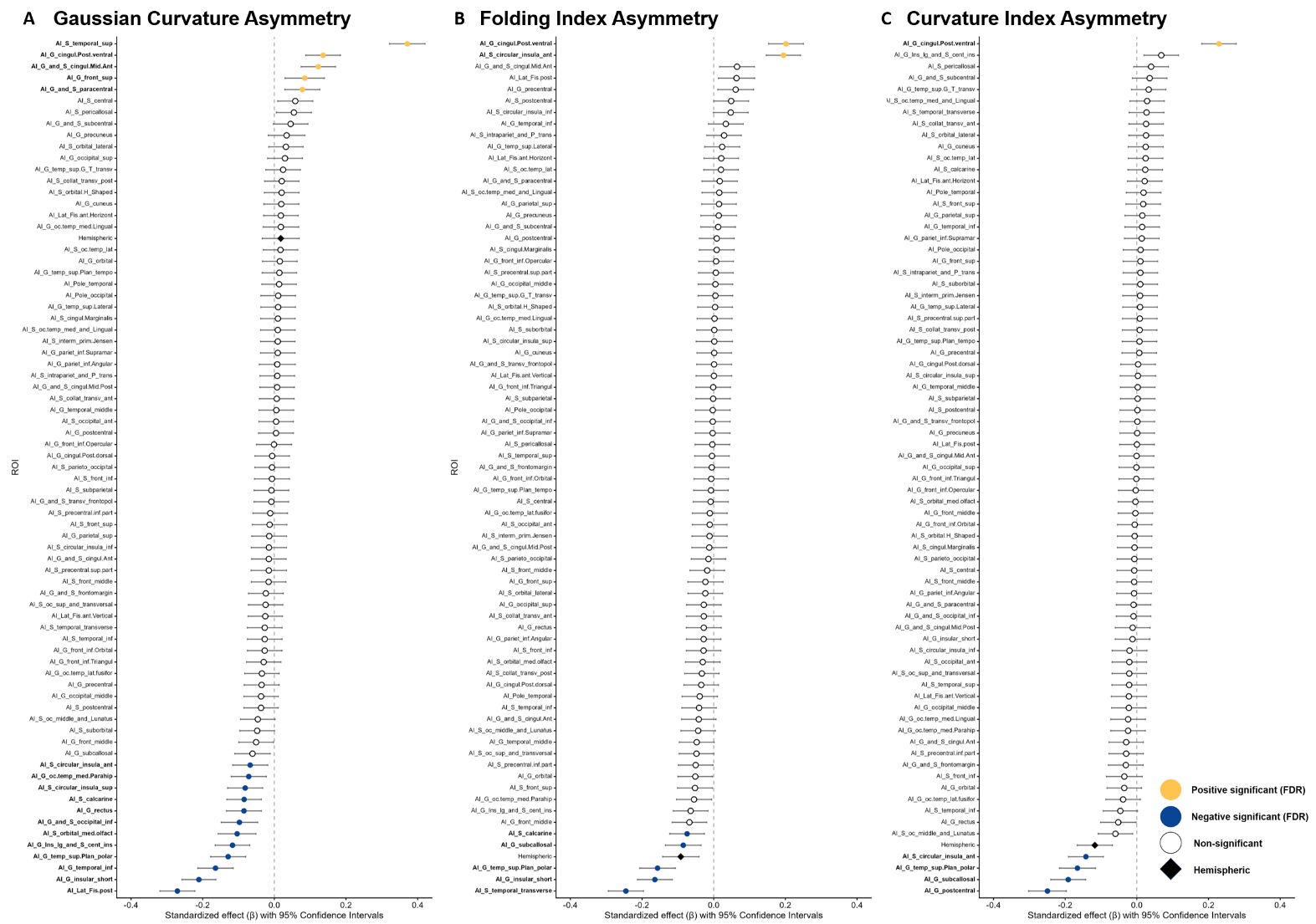

**Figure S6. Sensitivity analysis excluding the Geneva cohort (leave-one-site-out analysis).** Associations between hallucinations and asymmetry indices of Gaussian curvature (A), folding index (B), and curvature index (C). Orange circles indicate regions with positive associations that survived false discovery rate (FDR) correction (*P*_FDR < 0.05), blue circles indicate regions with negative associations that survived FDR correction, and white circles indicate non-significant regions. Black diamonds denote hemispheric asymmetry indices. All results are presented as standardized regression coefficients (β) with 95% confidence intervals. Region of interest (ROI) names correspond to the Destrieux cortical atlas abbreviations.

**Figure S7**

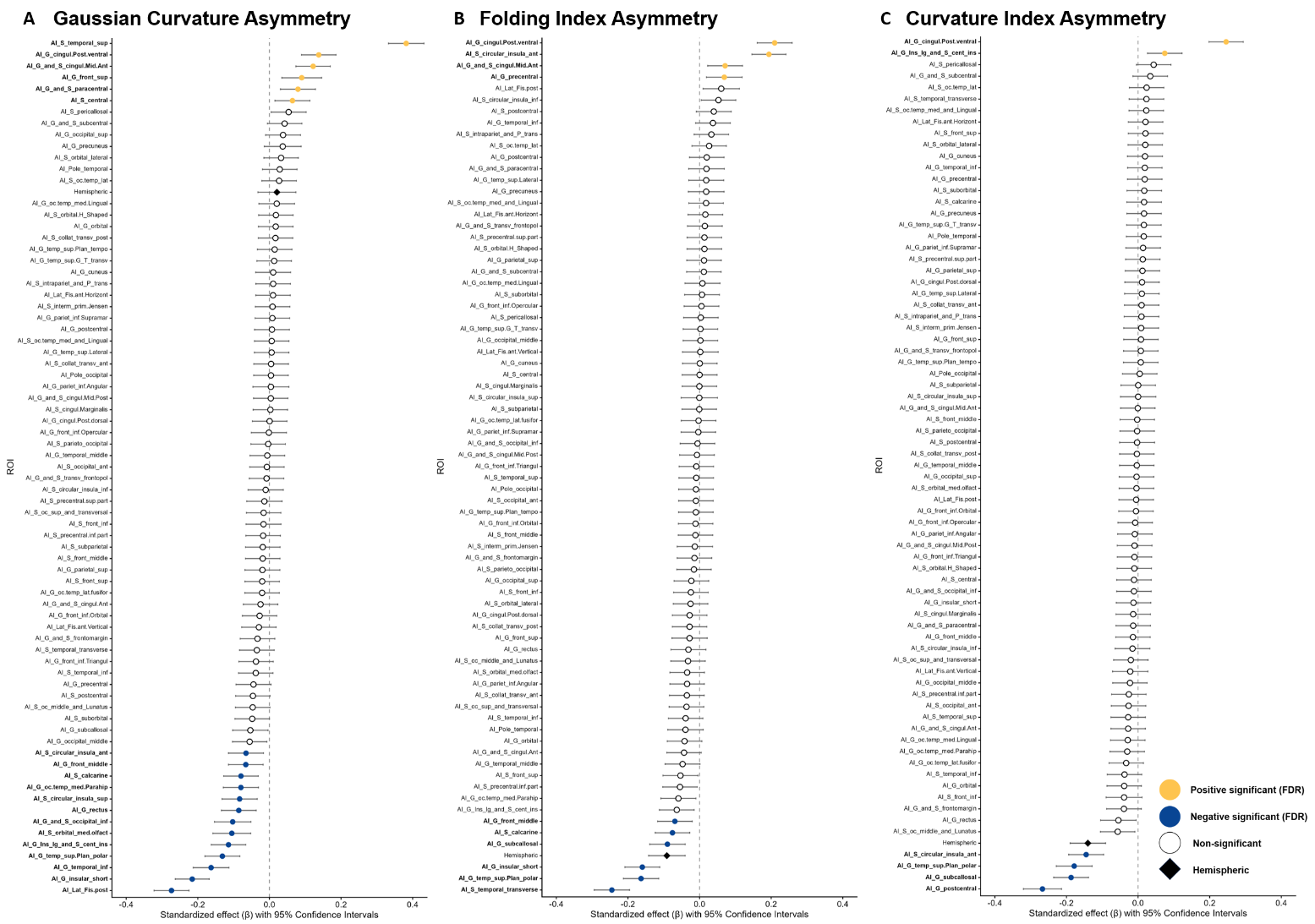

**Figure S7. Sensitivity analysis excluding the IGP cohort (leave-one-site-out analysis).** Associations between hallucinations and asymmetry indices of Gaussian curvature (A), folding index (B), and curvature index (C). Orange circles indicate regions with positive associations that survived false discovery rate (FDR) correction (*P*_FDR < 0.05), blue circles indicate regions with negative associations that survived FDR correction, and white circles indicate non-significant regions. Black diamonds denote hemispheric asymmetry indices. All results are presented as standardized regression coefficients (β) with 95% confidence intervals. Region of interest (ROI) names correspond to the Destrieux cortical atlas abbreviations.

**Figure S8**

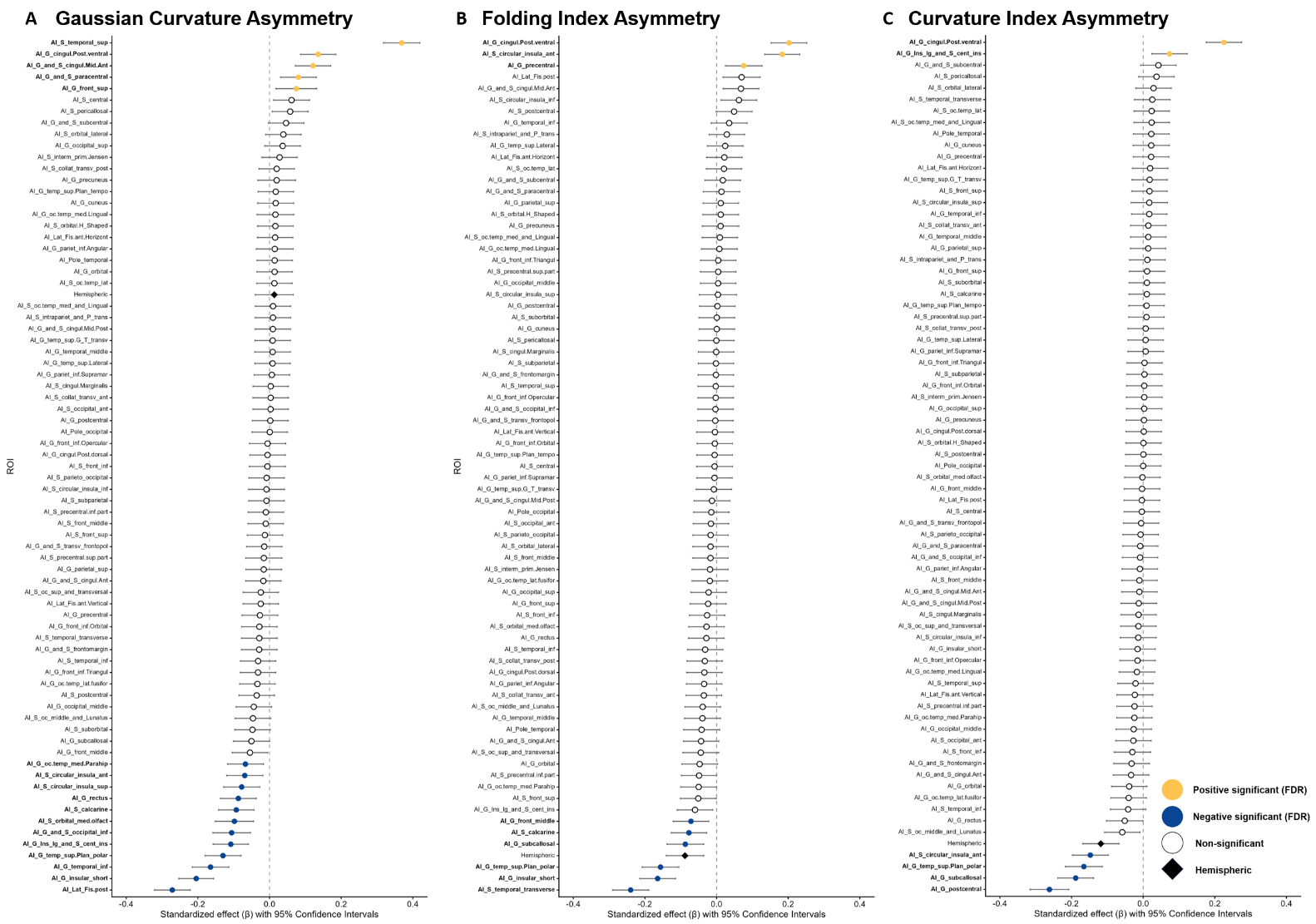

**Figure S8. Sensitivity analysis excluding the Marburg cohort (leave-one-site-out analysis).** Associations between hallucinations and asymmetry indices of Gaussian curvature (A), folding index (B), and curvature index (C). Orange circles indicate regions with positive associations that survived false discovery rate (FDR) correction (*P*_FDR < 0.05), blue circles indicate regions with negative associations that survived FDR correction, and white circles indicate non-significant regions. Black diamonds denote hemispheric asymmetry indices. All results are presented as standardized regression coefficients (β) with 95% confidence intervals. Region of interest (ROI) names correspond to the Destrieux cortical atlas abbreviations.

**Figure S9**

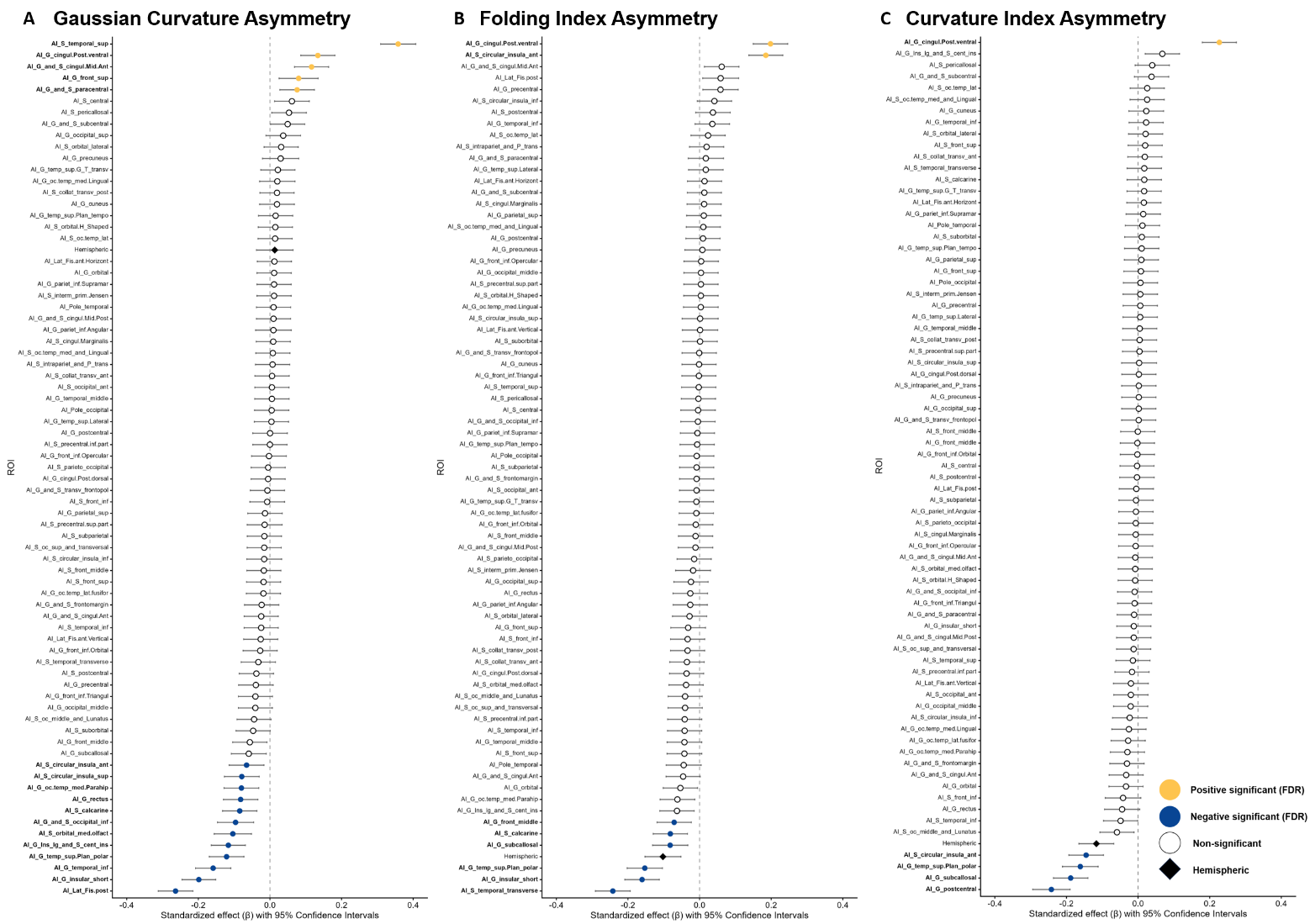

**Figure S9. Sensitivity analysis excluding the Münster cohort (leave-one-site-out analysis).** Associations between hallucinations and asymmetry indices of Gaussian curvature (A), folding index (B), and curvature index (C). Orange circles indicate regions with positive associations that survived false discovery rate (FDR) correction (*P*_FDR < 0.05), blue circles indicate regions with negative associations that survived FDR correction, and white circles indicate non-significant regions. Black diamonds denote hemispheric asymmetry indices. All results are presented as standardized regression coefficients (β) with 95% confidence intervals. Region of interest (ROI) names correspond to the Destrieux cortical atlas abbreviations.

**Figure S10**

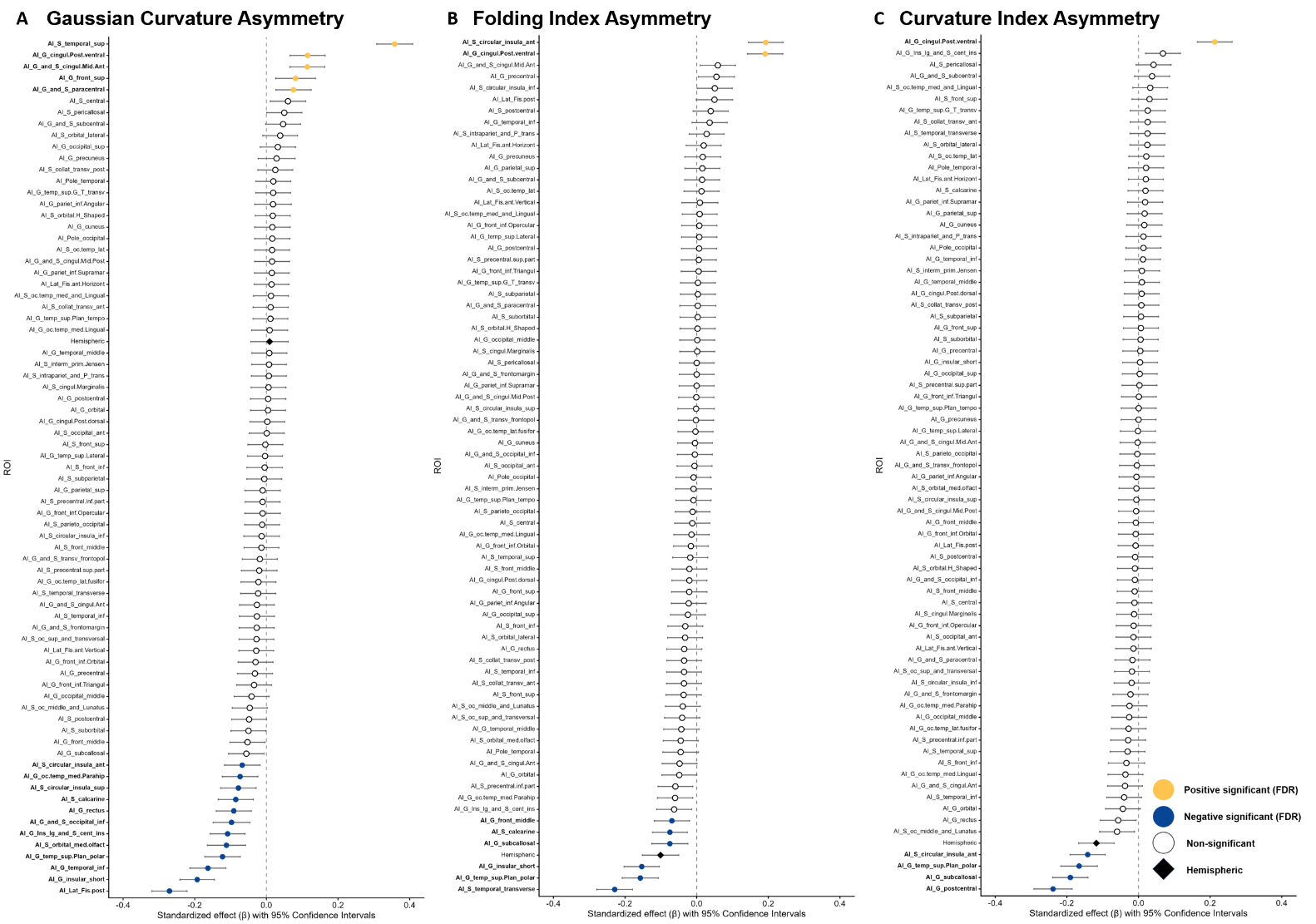

**Figure S10. Sensitivity analysis excluding the NU cohort (leave-one-site-out analysis).** Associations between hallucinations and asymmetry indices of Gaussian curvature (A), folding index (B), and curvature index (C). Orange circles indicate regions with positive associations that survived false discovery rate (FDR) correction (*P*_FDR < 0.05), blue circles indicate regions with negative associations that survived FDR correction, and white circles indicate non-significant regions. Black diamonds denote hemispheric asymmetry indices. All results are presented as standardized regression coefficients (β) with 95% confidence intervals. Region of interest (ROI) names correspond to the Destrieux cortical atlas abbreviations.

**Figure S11**

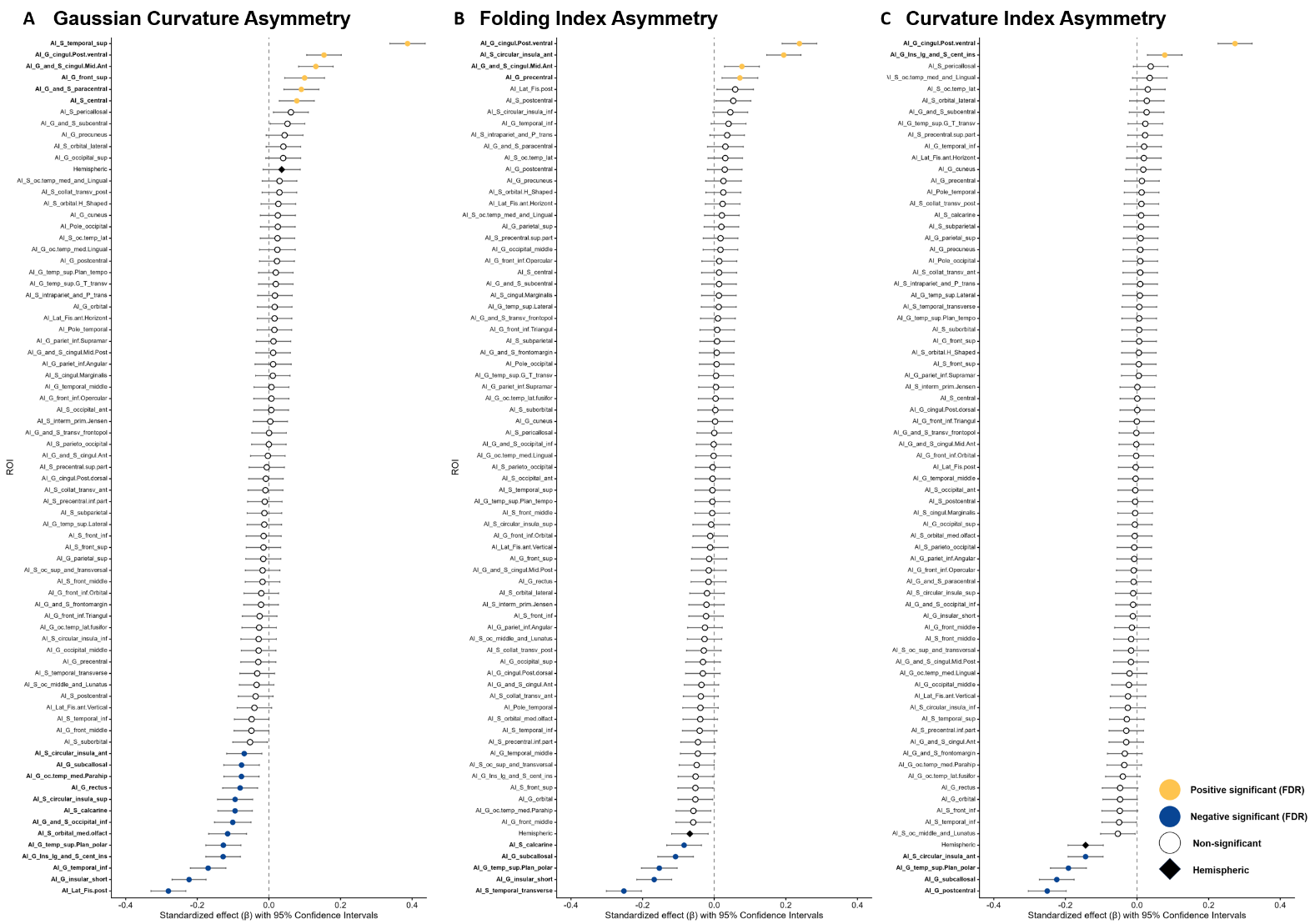

**Figure S11. Sensitivity analysis excluding the OLIN cohort (leave-one-site-out analysis).** Associations between hallucinations and asymmetry indices of Gaussian curvature (A), folding index (B), and curvature index (C). Orange circles indicate regions with positive associations that survived false discovery rate (FDR) correction (*P*_FDR < 0.05), blue circles indicate regions with negative associations that survived FDR correction, and white circles indicate non-significant regions. Black diamonds denote hemispheric asymmetry indices. All results are presented as standardized regression coefficients (β) with 95% confidence intervals. Region of interest (ROI) names correspond to the Destrieux cortical atlas abbreviations.

**Figure S12**

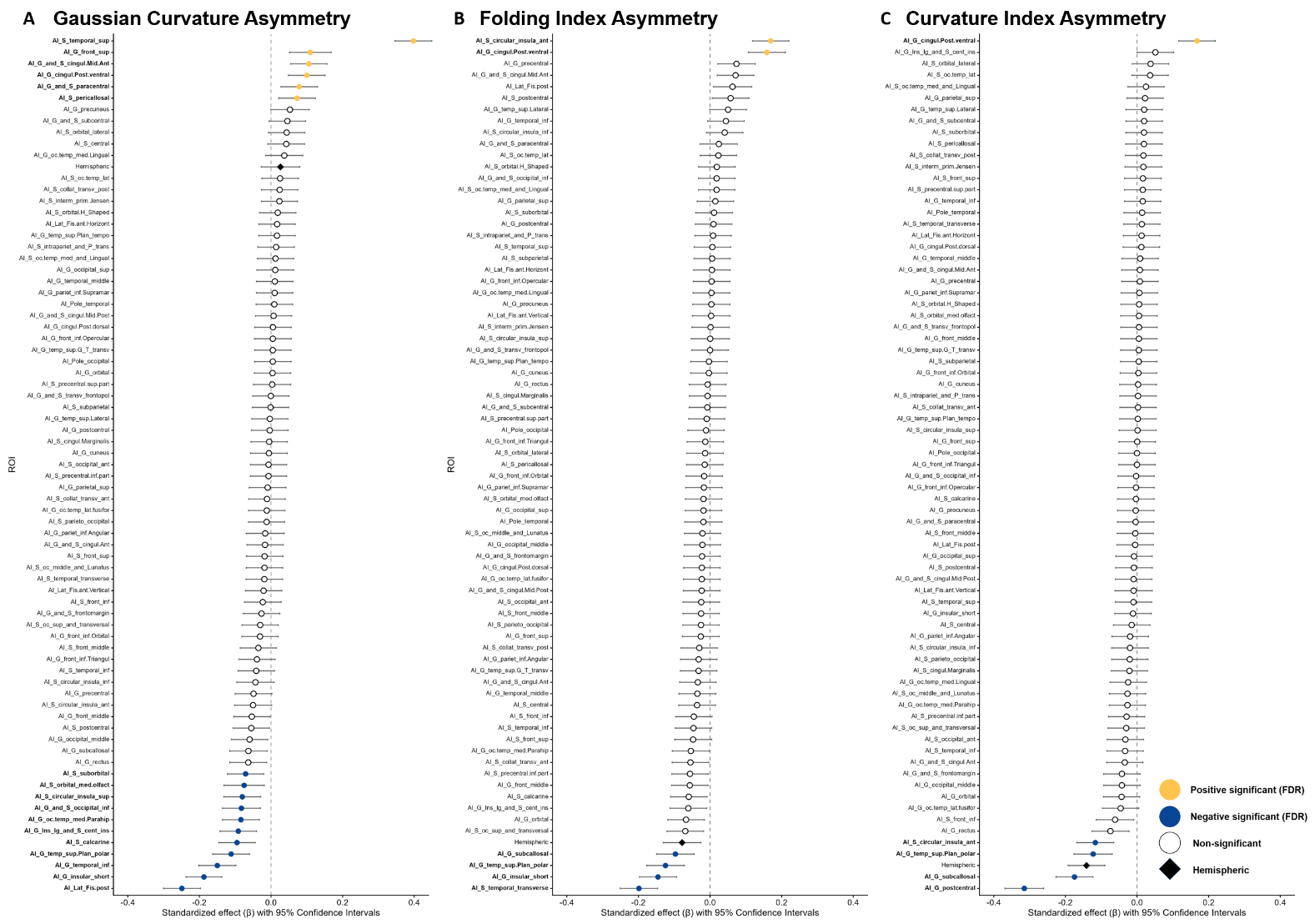

**Figure S12. Sensitivity analysis excluding the PAFIP cohort (leave-one-site-out analysis).** Associations between hallucinations and asymmetry indices of Gaussian curvature (A), folding index (B), and curvature index (C). Orange circles indicate regions with positive associations that survived false discovery rate (FDR) correction (*P*_FDR < 0.05), blue circles indicate regions with negative associations that survived FDR correction, and white circles indicate non-significant regions. Black diamonds denote hemispheric asymmetry indices. All results are presented as standardized regression coefficients (β) with 95% confidence intervals. Region of interest (ROI) names correspond to the Destrieux cortical atlas abbreviations.

**Figure S13**

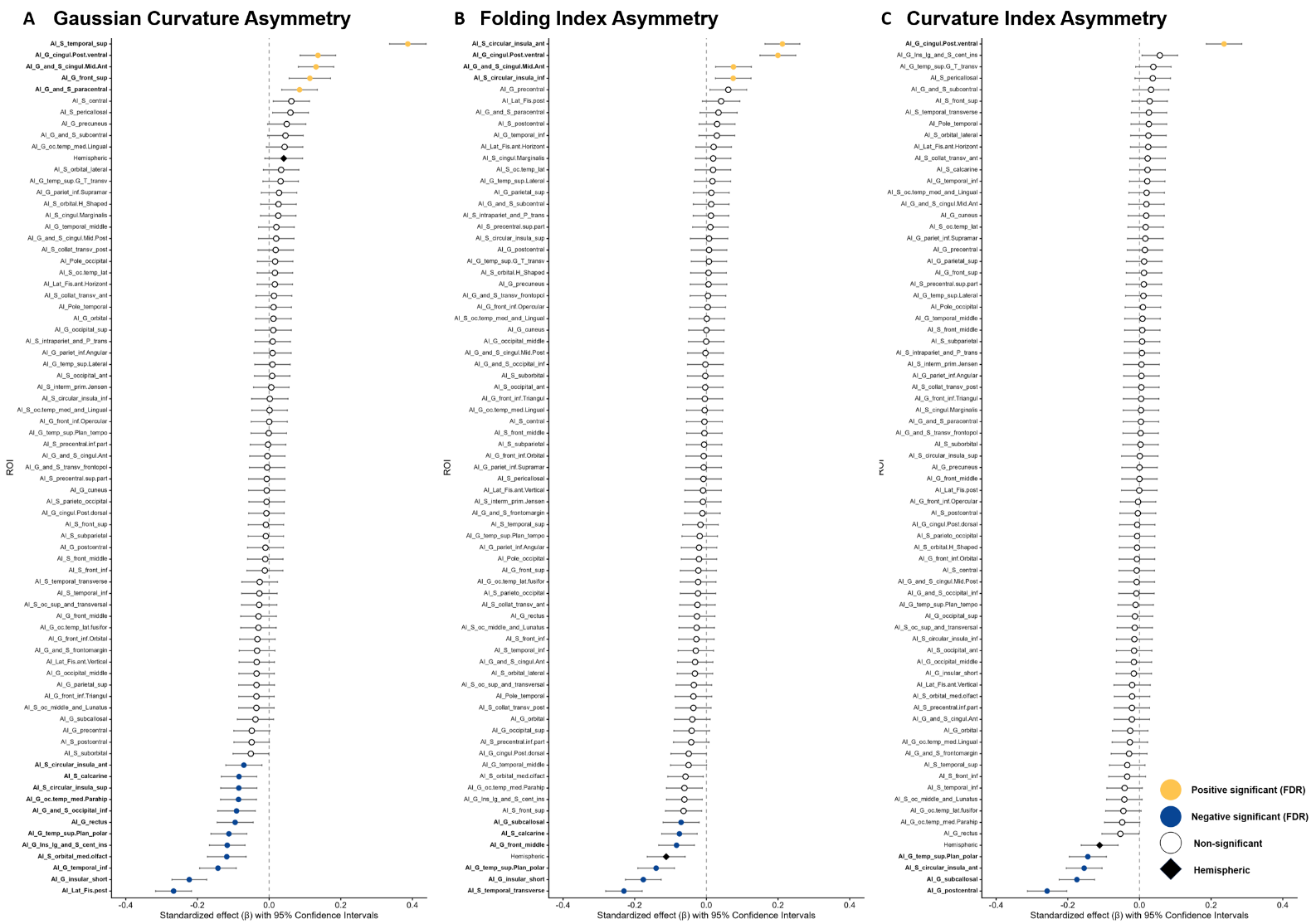

**Figure S13. Sensitivity analysis excluding the RomeSL cohort (leave-one-site-out analysis).** Associations between hallucinations and asymmetry indices of Gaussian curvature (A), folding index (B), and curvature index (C). Orange circles indicate regions with positive associations that survived false discovery rate (FDR) correction (*P*_FDR < 0.05), blue circles indicate regions with negative associations that survived FDR correction, and white circles indicate non-significant regions. Black diamonds denote hemispheric asymmetry indices. All results are presented as standardized regression coefficients (β) with 95% confidence intervals. Region of interest (ROI) names correspond to the Destrieux cortical atlas abbreviations.

**Figure S14**

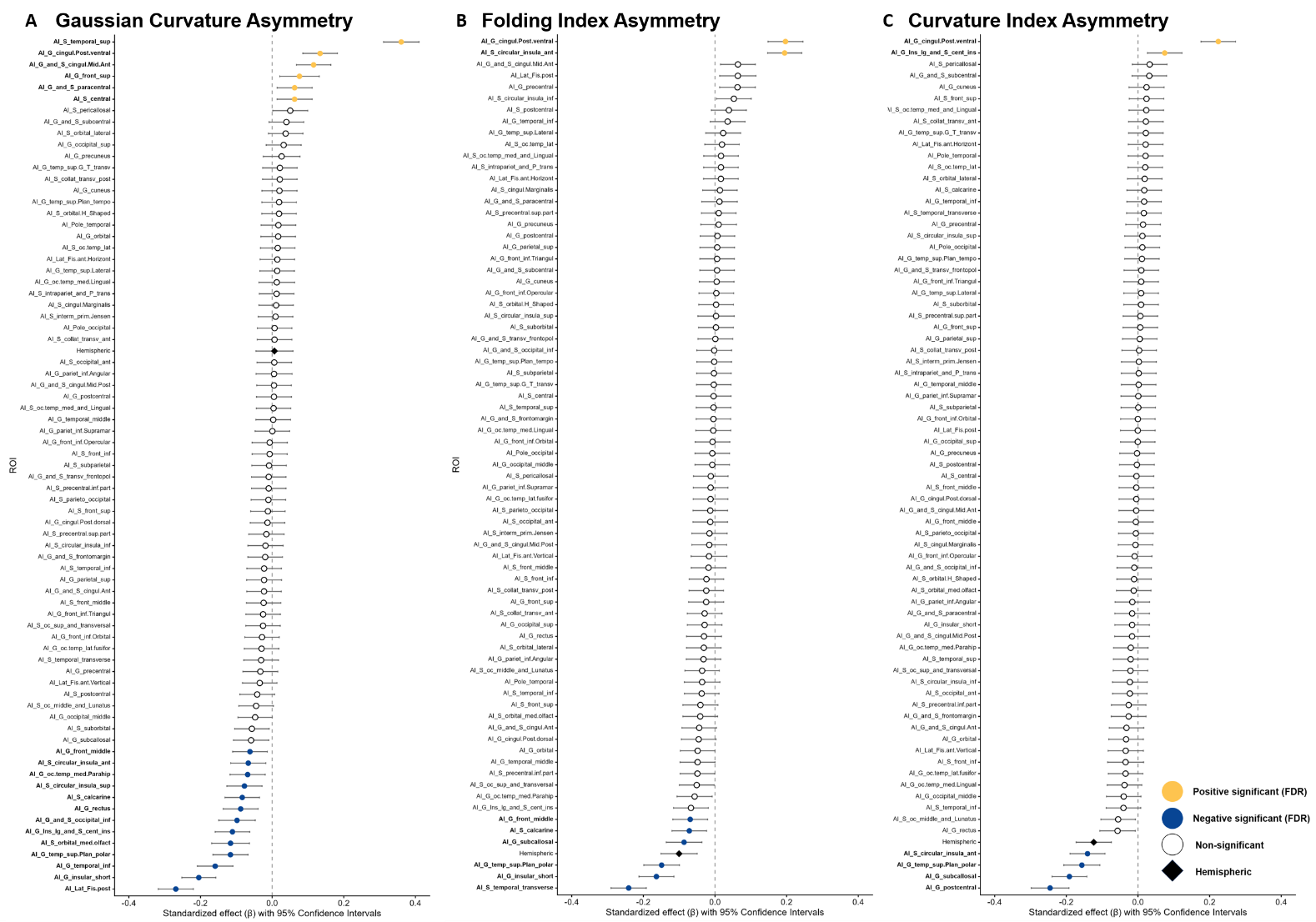

**Figure S14. Sensitivity analysis excluding the SCORE cohort (leave-one-site-out analysis).** Associations between hallucinations and asymmetry indices of Gaussian curvature (A), folding index (B), and curvature index (C). Orange circles indicate regions with positive associations that survived false discovery rate (FDR) correction (*P*_FDR < 0.05), blue circles indicate regions with negative associations that survived FDR correction, and white circles indicate non-significant regions. Black diamonds denote hemispheric asymmetry indices. All results are presented as standardized regression coefficients (β) with 95% confidence intervals. Region of interest (ROI) names correspond to the Destrieux cortical atlas abbreviations.

**Figure S15**

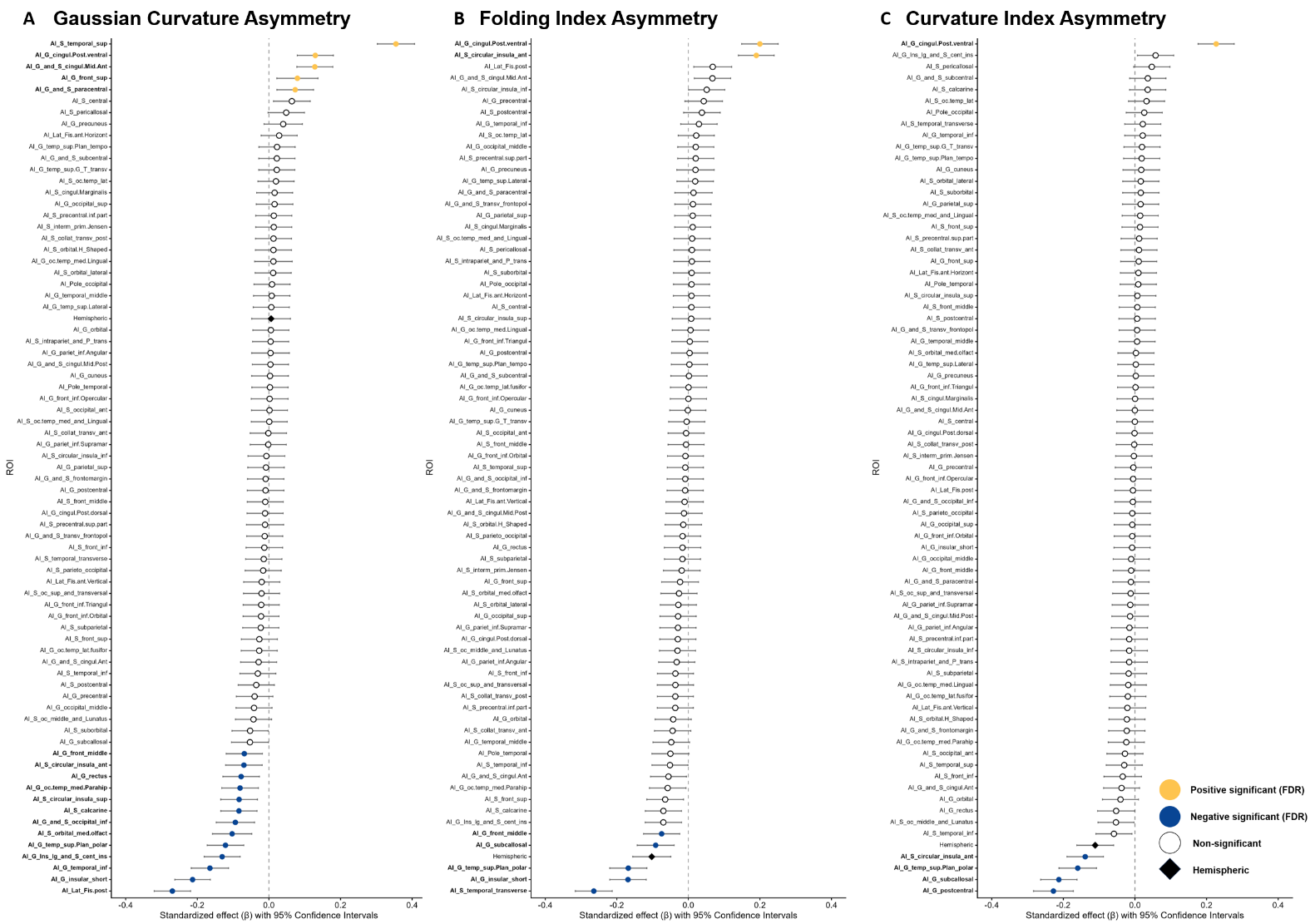

**Figure S15. Sensitivity analysis excluding the Singapore cohort (leave-one-site-out analysis).** Associations between hallucinations and asymmetry indices of Gaussian curvature (A), folding index (B), and curvature index (C). Orange circles indicate regions with positive associations that survived false discovery rate (FDR) correction (*P*_FDR < 0.05), blue circles indicate regions with negative associations that survived FDR correction, and white circles indicate non-significant regions. Black diamonds denote hemispheric asymmetry indices. All results are presented as standardized regression coefficients (β) with 95% confidence intervals. Region of interest (ROI) names correspond to the Destrieux cortical atlas abbreviations.

**Figure S16**

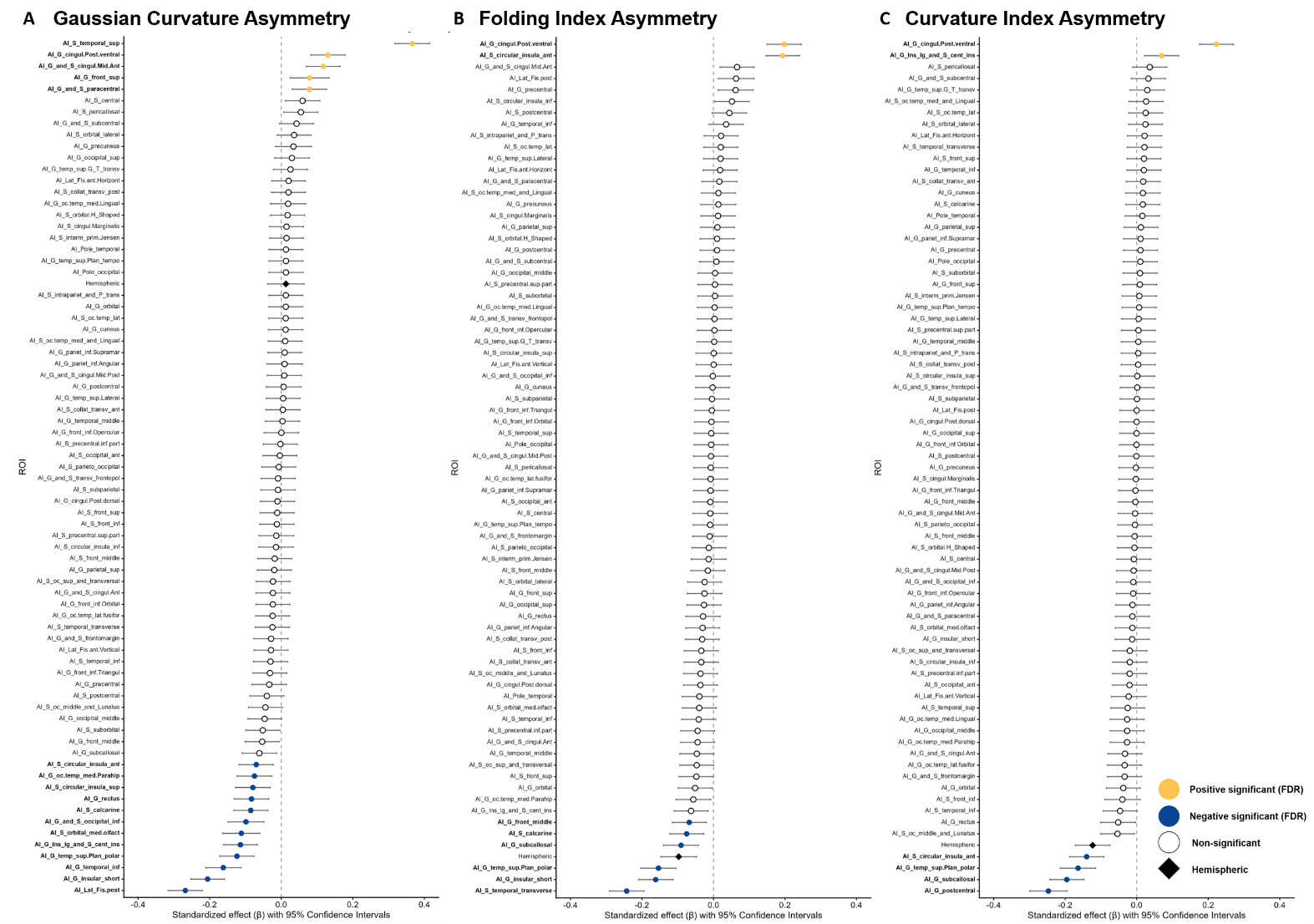

**Figure S16. Sensitivity analysis excluding the SWIFT cohort (leave-one-site-out analysis).** Associations between hallucinations and asymmetry indices of Gaussian curvature (A), folding index (B), and curvature index (C). Orange circles indicate regions with positive associations that survived false discovery rate (FDR) correction (*P*_FDR < 0.05), blue circles indicate regions with negative associations that survived FDR correction, and white circles indicate non-significant regions. Black diamonds denote hemispheric asymmetry indices. All results are presented as standardized regression coefficients (β) with 95% confidence intervals. Region of interest (ROI) names correspond to the Destrieux cortical atlas abbreviations.

**Figure S17**

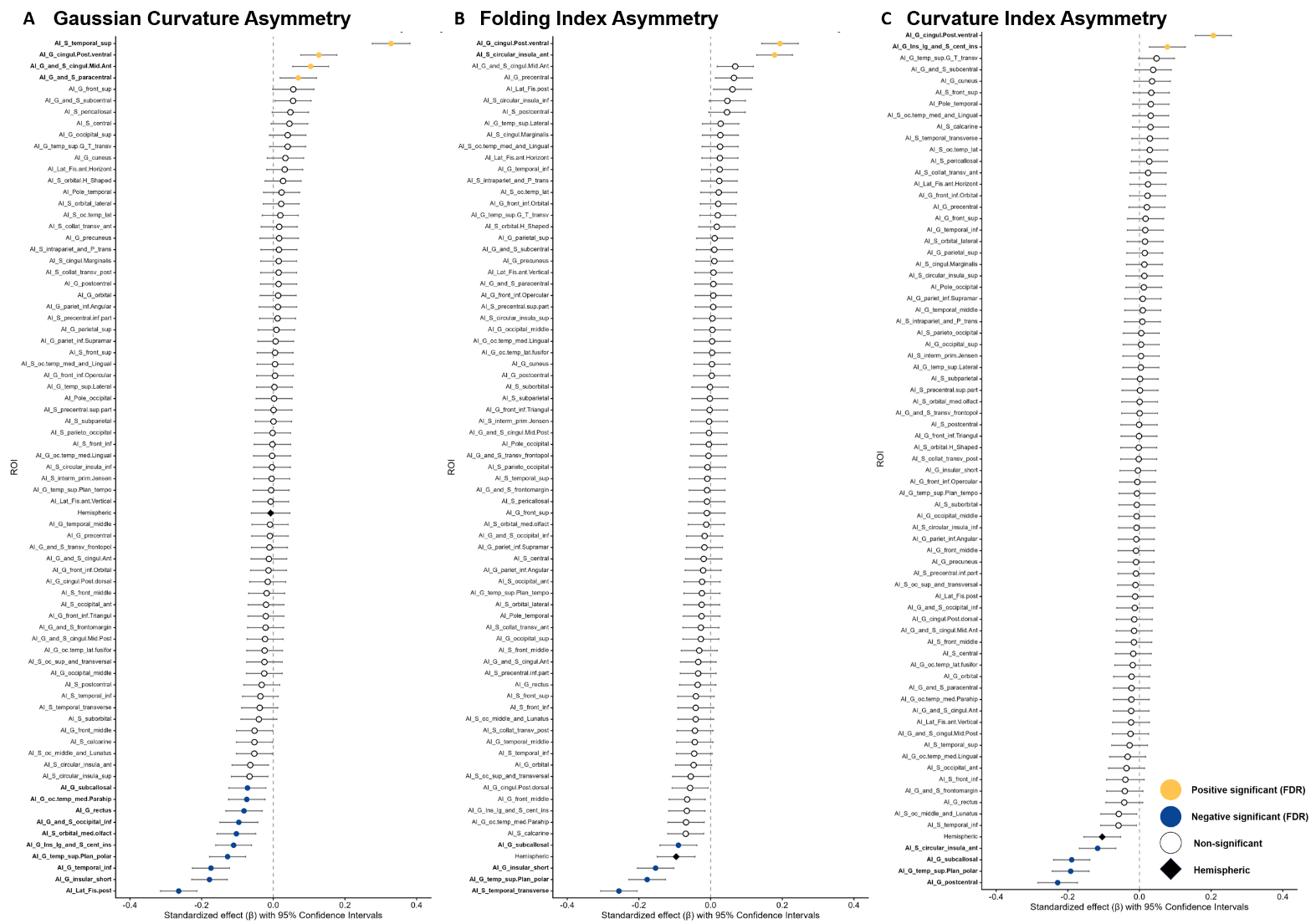

**Figure S17. Sensitivity analysis excluding the TOP cohort (leave-one-site-out analysis).** Associations between hallucinations and asymmetry indices of Gaussian curvature (A), folding index (B), and curvature index (C). Orange circles indicate regions with positive associations that survived false discovery rate (FDR) correction (*P*_FDR < 0.05), blue circles indicate regions with negative associations that survived FDR correction, and white circles indicate non-significant regions. Black diamonds denote hemispheric asymmetry indices. All results are presented as standardized regression coefficients (β) with 95% confidence intervals. Region of interest (ROI) names correspond to the Destrieux cortical atlas abbreviations.

**Figure S18**

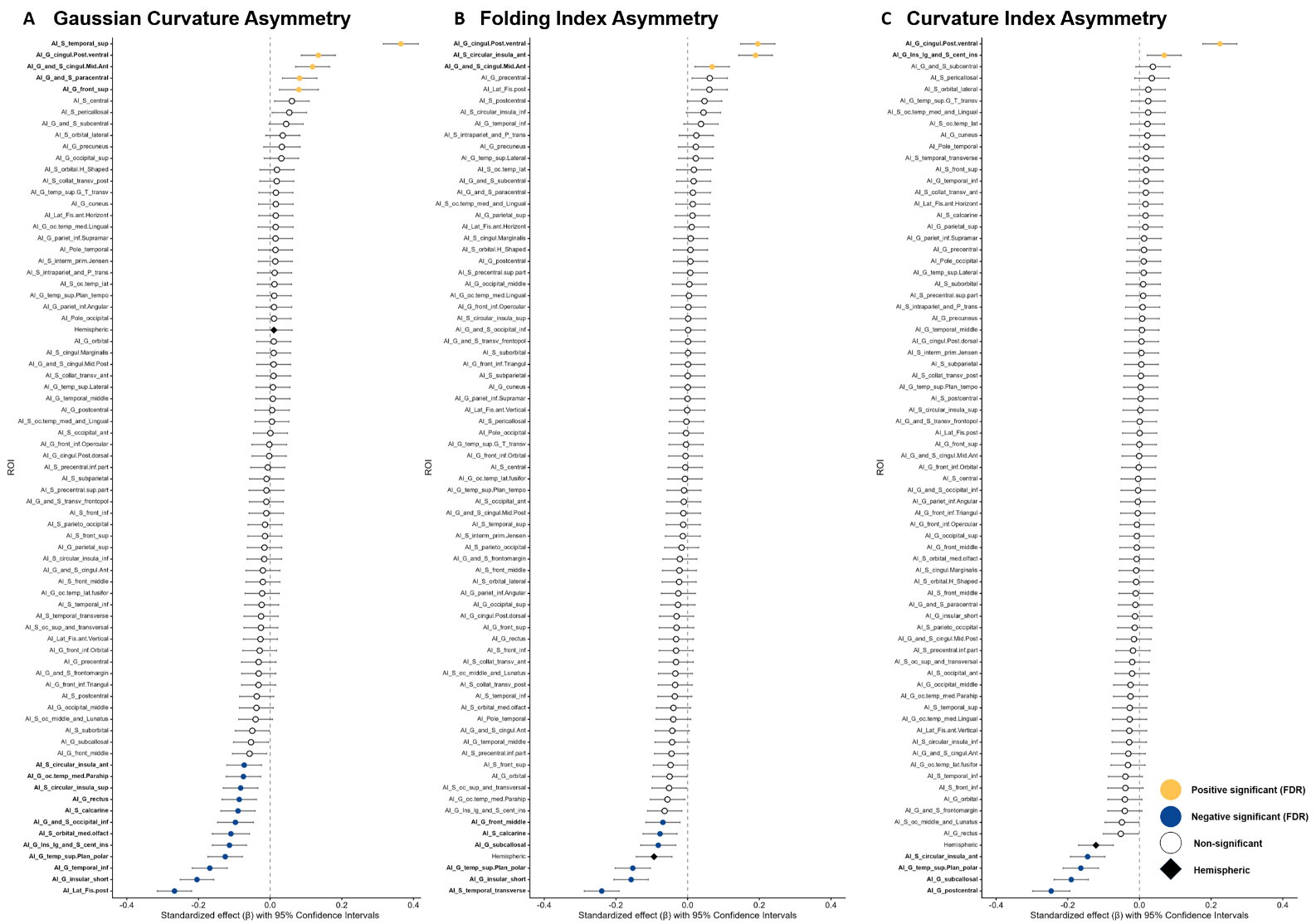

**Figure S18. Sensitivity analysis excluding the UCISZ cohort (leave-one-site-out analysis).** Associations between hallucinations and asymmetry indices of Gaussian curvature (A), folding index (B), and curvature index (C). Orange circles indicate regions with positive associations that survived false discovery rate (FDR) correction (*P*_FDR < 0.05), blue circles indicate regions with negative associations that survived FDR correction, and white circles indicate non-significant regions. Black diamonds denote hemispheric asymmetry indices. All results are presented as standardized regression coefficients (β) with 95% confidence intervals. Region of interest (ROI) names correspond to the Destrieux cortical atlas abbreviations.

**Figure S19**

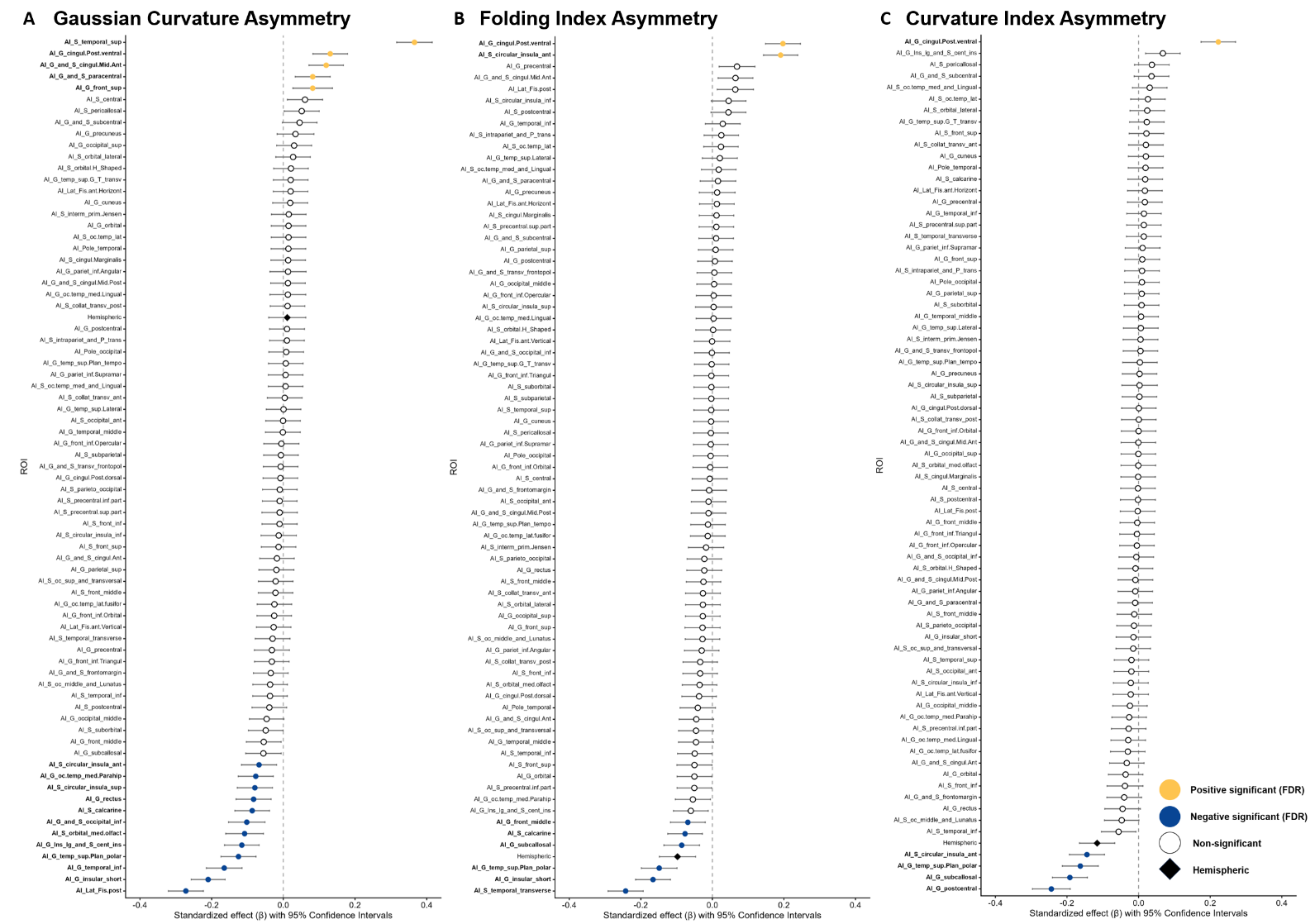

**Figure S19. Sensitivity analysis excluding the Zürich cohort (leave-one-site-out analysis).** Associations between hallucinations and asymmetry indices of Gaussian curvature (A), folding index (B), and curvature index (C). Orange circles indicate regions with positive associations that survived false discovery rate (FDR) correction (*P*_FDR < 0.05), blue circles indicate regions with negative associations that survived FDR correction, and white circles indicate non-significant regions. Black diamonds denote hemispheric asymmetry indices. All results are presented as standardized regression coefficients (β) with 95% confidence intervals. Region of interest (ROI) names correspond to the Destrieux cortical atlas abbreviations.
